# (I Hear) Every Breath you Take: Misophonic Distress as a Severity Spectrum

**DOI:** 10.64898/2026.11.28.26368997

**Authors:** Jessica Y. Choi, Skye C. Napolitano, Shaurya N. Dave, Andrada D. Neacsiu

## Abstract

**Background:** Misophonia is characterized by intense emotional and physiological reactions to specific trigger sounds. Prior research has relied on categorical group designs and small, researcher-classified stimulus sets, leaving unanswered whether reactivity scales continuously with disorder severity and whether participant-perceived sound classifications improve prediction of responses.

**Methods:** Fifty-six age-matched adults (28 misophonia, 28 clinical controls with elevated emotion dysregulation) completed an experimental sound task comprising 89 researcher-classified misophonic, aversive, and neutral sounds. Skin conductance responses (SCR), galvanic skin response (GSR) amplitude, emotional valence, intensity, and emotion labels were recorded. Participants with misophonia additionally rated whether each sound was or was not a personal trigger. Inferential and Bayesian mixed-effects models tested whether misophonia severity (AMISOS-R) moderated sound-type effects on physiological and emotional outcomes, and whether participant and researcher classifications agreed.

**Results:** Misophonia severity interacted with sound type for SCR frequency, valence, and emotional intensity: higher severity predicted greater reactivity specifically during misophonic trials, while an inverse pattern emerged for aversive sounds. Emotion-label distributions differed by sound type: misophonic sounds were associated with relatively greater disgust and lower fear/anxiety than neutral sounds, whereas aversive sounds were associated with relatively greater sadness; these patterns were not reliably moderated by severity. GSR amplitude showed no severity-by-sound-type interaction. Participant and researcher sound classifications showed substantial agreement (Cohen’s κ = 0.67). Participant-classified misophonic sounds elicited greater intensity and more disgust and anger than aversive sounds. Conclusion: These results support an appraisal-based account of misophonia in which severity shapes the magnitude and the unique properties of emotional response profiles. Sympathetic arousal appears to be a less sensitive index of severity-related differences than self-reported affect, pointing to higher-order cognitive and emotional processes as primary targets for future research and intervention.

## Introduction

Misophonia is a clinically significant condition characterized by intense emotional and physiological reactions to specific, often mundane sounds (Schroder et al., 2013; Swedo et al., 2022). Although it shares features with broader emotion dysregulation, including elevated negative affect, sympathetic arousal, difficulty disengaging from aversive stimuli (Guetta et al., 2022; Dixon et al., 2024; Cassiello-Robbins et al., 2020), misophonia is distinguishable by the selectivity of its trigger profile. Reactions emerge in response to particular auditory cues rather than to negative affect or aversive stimuli broadly (Schroder et al., 2013; Kumar et al., 2017; Swedo et al., 2022). Theoretical accounts have situated misophonia within frameworks of aberrant salience and conditioned threat responding (Kumar et al., 2017; Jastreboff & Jastreboff, 2014; Rosenthal et al., 2021), with emotion dysregulation identified as central to its clinical presentation (Dixon et al., 2024; Guetta et al., 2022). These distinct and shared properties of misophonia and emotion dysregulation raise questions about whether differences between these clinical groups, as well as within people with misophonia, are driven by the severity of the clinical presentation, perception of triggers, or some combination thereof. To understand impairment in misophonia, significant efforts have been made to explicate the physiological and emotional responses to trigger sounds, as well as how sounds are perceived.

For example, studies using skin conductance response (SCR) and heart rate (HR) to examine responses in misophonic reactions have consistently demonstrated that individuals with misophonia exhibit greater autonomic reactivity to misophonic sounds relative to aversive and neutral sounds – a pattern not observed in non-clinical controls (Edelstein et al., 2013; Kumar et al., 2017; Samermit et al., 2022; Neacsiu et al., 2024; Grossini et al., 2022). Comparisons including neutral sounds suggest that this elevated reactivity is trigger-specific rather than a generalized heightened pattern of arousal (Schroder et al., 2019). Further, the response does not reduce to acoustic unpleasantness: misophonic reactivity is attenuated by manipulating perceived sound source to non-human or animal sources (Edelstein et al., 2020), amplified by perceptual clarity of the trigger (Savard et al., 2022), and modulated by audiovisual congruence (Samermit et al., 2022). These findings establish a reliable group-level difference in physiological reactivity to standardized, researcher-defined sound categories.

However, this work has two fundamental limitations. First, prior work has predominantly treated misophonia categorically. Whether reactivity scales continuously with severity, rather than reflecting a uniform threshold effect, has not been examined, leaving open a fundamental question about the dose-response relationship between misophonic distress and autonomic reactivity. Second, research has relied on small, standardized audio stimuli sets (n = 10-20), in which researchers select and classify sounds, whether neutral, misophonic, or more generally aversive (e.g., Edelstein et al., 2013; Kumar et al., 2017; Trumbull et al., 2024). This approach assumes that a sound commonly associated with misophonia will function as a trigger for any given individual — an assumption that is rarely tested. Critically, misophonic responses are highly context- and appraisal-dependent, whereby the same sound may provoke a strong reaction in one setting but not another (Jastreboff & Jastreboff, 2014; Edelstein et al., 2020), and affective responses depend critically on whether a sound is appraised as a personal trigger rather than merely aversive (Savard et al., 2022). Selecting stimuli naive to participant-classified designations risks failing to elicit the phenomenon under study, with direct consequences for the validity of physiological findings. Accordingly, leaving untested both severity of misophonia and stimuli set size/classification represent two critical gaps in extant literature.

The present study addressed both gaps simultaneously. We examined autonomic (SCR) responses to researcher-classified misophonic, aversive, and neutral sounds across individuals varying continuously in misophonia severity, enabling the first test of whether reactivity scales with severity. We also employed 89 sounds, drawn from multiple databases, compared to the 10 to 20 sounds in existing studies, and obtained participants’ own classification of each sound to directly compare reactivity under the two classification schemes. We tested four hypotheses: (H1) misophonia severity would interact with sound type to predict sympathetic arousal, with stronger effects for misophonic sounds; (H2) severity would likewise interact with sound type to predict negative emotional responding; (H3) researcher- and participant-classified sound designations would show meaningful concordance; and (H4) within the misophonia group, personally classified triggers would elicit greater arousal and more intense negative affect than researcher-classified misophonic sounds alone.

## Methods

### Participants and Procedures

The parent study was registered on ClinicalTrials.gov (NCT04348591) and conducted between October 2020 and May 2022. All study procedures were approved by the Duke Health Institutional Review Board (Pro #00103863), and all participants provided written informed consent. Participants were recruited through online advertisements, social media platforms, flyers, and outreach via the electronic medical record. Adults interested in the study first completed an online screening questionnaire, followed by a phone screen if they met the initial eligibility criteria. The final sample size reflects individuals who completed a phone screen, intake interview, and met eligibility criteria as outlined in the original paper from this study (for more detail, see Neacsiu et al. (2024) and Figure S1 in *Supplemental Materials*). For these analyses, the final sample included 56 age- and gender-matched participants who provided analyzable baseline physiological data, with 28 participants per group.

Participants included 3 male and 53 female adults aged 18–54 years (*M* = 28.38, SD = 8.91). Participants either reported clinically significant misophonia symptoms in the misophonia group or met criteria for a DSM-5 disorder (excluding active substance use disorders, psychotic disorders, and Bipolar I disorder) and reported elevated emotional dysregulation in the clinical control group. Of note, no one in the clinical control group met the threshold for misophonia. Groups did not differ significantly in age (*F*(1,55) = 0.374, *p* = .544) or gender distribution (χ²(4) = 0.352, *p* = .553).

Analyses herein are secondary with different analytic goals from the original paper (Neacsiu et al., 2024). Because the original sample size planning was not optimized for these analyses, a simulation-based sensitivity analysis was conducted using the *simr* package (Green, 2016). Power simulations based on the most computationally complex model (Bayesian multinomial ordinal model predicting emotion label responses) indicated that, with N = 56, the study had approximately 80% power to detect effects of *b* ≥ 2.0 (*OR* = 7.39). Smaller effects, particularly interactions involving misophonia severity, may not have been reliably detectable.

### Group Definition and Screening Criteria

Clinically significant misophonia was defined as scores of 2 or higher on both MQ subscales and at least 7 on the MQ severity scale. Elevated emotion dysregulation was defined as having a total score of 89 or higher on the Difficulties in Emotion Regulation Scale (DERS; Gratz & Roemer, 2004), consistent with prior work (CITATION BLINDED, 2024). The control group was intentionally characterized by high emotion dysregulation but low misophonia symptoms, allowing for a clinical comparison that isolates effects specific to misophonia rather than general distress. Participants in the misophonia group were not excluded based on emotion dysregulation. As expected, groups differed in misophonia severity, with higher MQ scores in the misophonia group (*M* = 43.71, *SD* = 5.24) than the clinical-control group (*M* = 19.75, *SD* = 10.92), *t*(38.81) = −10.47, *p* < .001, mean difference = 23.96. In contrast, the control group reported greater overall emotion regulation difficulties at intake (DERS *M* = 112.96, *SD* = 15.64) than the misophonia group (M = 92.00, SD = 20.80), *t*(53) = 4.21, *p* < .001, mean difference = 20.96 The misophonia group also reported higher AMISOS-R severity (*M* = 24.11, *SD* = 5.96) than the clinical-control group (*M* = 6.04, *SD* = 4.48).

### Intake Session

Following written informed consent, participants completed a structured intake assessment. Diagnostic evaluations were conducted using the Structured Clinical Interview for DSM-5 Disorders and the Structured Clinical Interview for DSM-5 Personality Disorders. Current DSM-5 diagnoses identified by the SCID-5 are summarized by group in Supplemental Table S2. Participants also completed a verbal intelligence assessment and a battery of self-report measures, including the Amsterdam Misophonia Scale-Revised (AMISOS-R) and the Misophonia Questionnaire (MQ).

### Questionnaires

#### Amsterdam Misophonia Scale-Revised (AMISOS-R)

The AMISOS-R is a revised version of the Amsterdam Misophonia Scale published by Schroder et al. (2013). The measure consists of 10 items assessing misophonia severity based on participants’ experiences with misophonic sounds over the past three days. Each item is rated on a 5-point Likert scale from 0 (not at all) to 4 (extreme), yielding total scores ranging from 0 to 40. Scores of 0-10 reflect normal to subclinical levels, 11-20 mild misophonia, 21-30 moderate to severe misophonia, and 31-40 severe to extreme misophonia (Cronbach’s α = 0.96).

#### Misophonia Questionnaire (MQ)

The Misophonia Questionnaire (MQ), developed by Wu et al. (2014), is a three-part measure assessing sensitivity to misophonic sounds and associated symptoms. The Symptom Scale is an 8-item scale evaluating sensitivity to seven common trigger sounds and one “other” category, rated on a 5-point Likert scale from 0 (not at all true) to 4 (always true). Participants who endorse at least “rarely true” (score ≥ 1) on any item complete the Emotions and Behaviors Scale, an 11-item scale assessing the frequency of ten specific reactions and one “other” reaction when exposed to these sounds, using a 5-point scale from 0 (“never”) to 4 (“always”). The MQ also includes a single-item severity rating in which participants rate the overall severity of their sound sensitivity on a 15-point scale, with higher scores indicating greater severity. Scores 1 to 3 indicate minimal to very mild symptoms, whereas scores 13 to 15 indicate very severe symptoms (Cronbach’s α = 0.87 for the Symptom subscale and 0.93 for the Emotions and Behaviors subscale).

### Experimental Sound Task

Participants who met eligibility criteria at intake were invited to complete an experimental sound task. During the task, participants were seated in a sound-attenuated room, wore noise-canceling headphones, and viewed stimuli on a computer. Psychophysiological data were collected using a BIOPAC MP150 system (Goleta, CA). Skin conductance was recorded from electrodes on the top of surface of the index and middle fingers of the non-dominant hand, whereas ECG electrodes were placed on the right wrist and left ankle. Signals were amplified, digitized, and processed using AcqKnowledge 4.1 software. Heart rate (HR) and galvanic skin response (GSR) were recorded continuously throughout the task.

The task was programmed in MATLAB and included three phases: a 180-second baseline, the sound presentation task, and a 180-second post-task period. All sounds were edited to a uniform duration of six seconds, and each sound presentation was followed by a six-second rating period (Figure 1). A total of 89 sounds were presented in randomized order, including 28 misophonic, 31 aversive, and 30 neutral stimuli. For the primary analyses, each stimulus was assigned a priori to a neutral, non-misophonic aversive, or misophonic category by the study team on the basis of its source and normative properties, independently of participants’ responses during the task. We, therefore, refer to them as “researcher-classified” throughout the paper. Sounds were drawn from the International Affective Digitized Sound System (IADS; n=64), publicly available sound databases (https://www.fesliyanstudios.com/royalty-free-sound-effects-download; n = 12), and prior literature (n = 25). The IADS provides standardized audio stimuli with normative ratings of valence and arousal, which were used to select neutral and non-misophonic aversive sounds. Misophonic sounds were selected based on previously identified trigger stimuli. Representative examples included chewing, lip-smacking, and sniffing for misophonic sounds; screams, alarms, and retching for aversive sounds; and rainfall and ambient office noise for neutral sounds. A complete list of all 89 stimuli by category is provided in Supplemental Table S3. Sounds were presented at a fixed system volume; individual files were not normalized for loudness.

**Figure 1.**
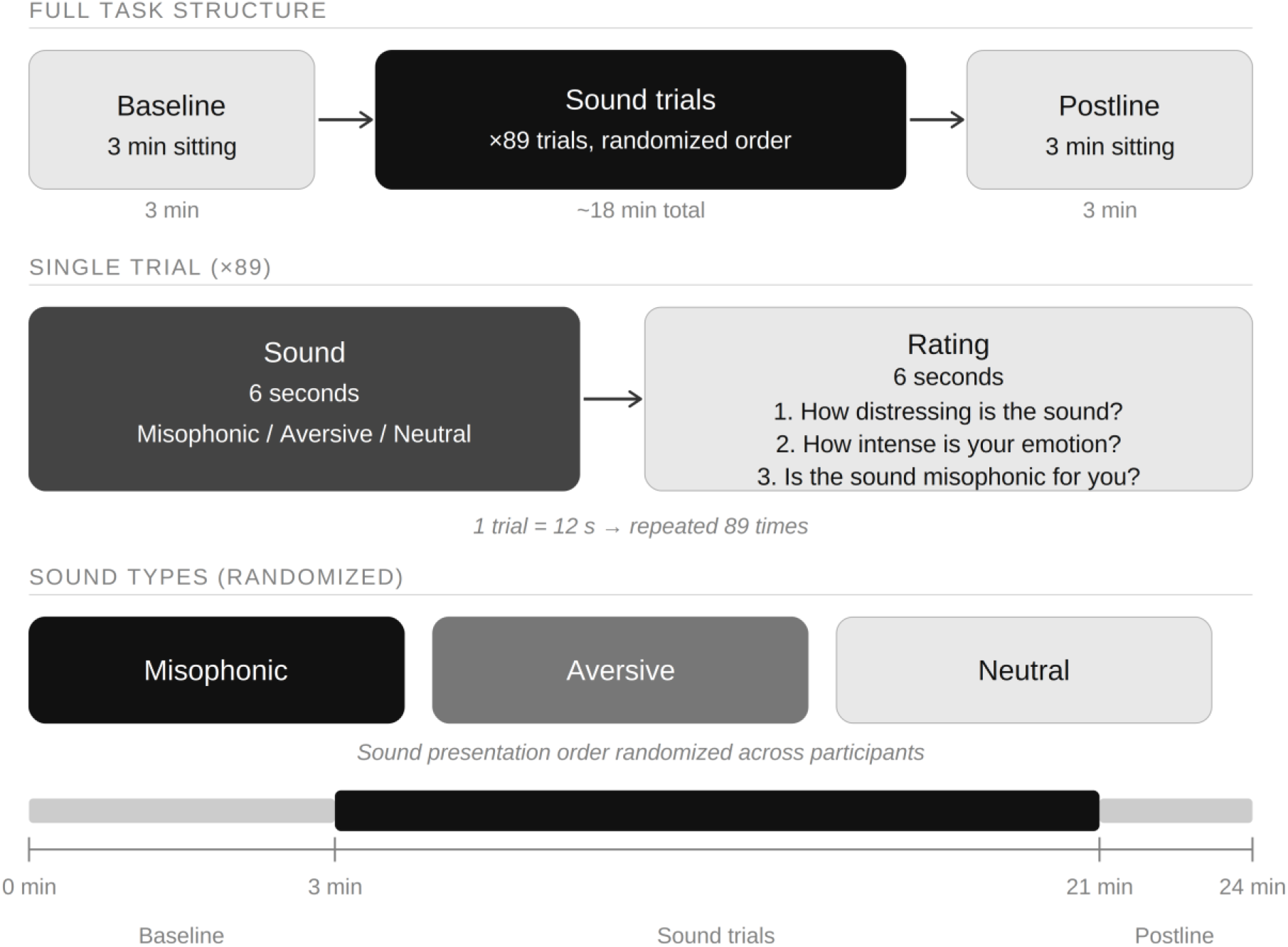
Experimental sound task structure. The task consisted of 3-min baseline and post-task resting periods surrounding 89 randomized sound trials. Each trial included a 6-s sound presentation followed by a 6-s rating period. The stimulus set comprised 28 researcher-classified misophonic, 31 aversive, and 30 neutral sounds.

Following each sound, participants rated its valence as positive, neutral, or negative and indicated the intensity of their emotional response on a five-point scale ranging from neutral to extremely negative. For sounds rated as negative, participants identified the primary emotion experienced from the following options: irritated/angry, disgusted, sad, or anxious/fearful. Ratings were entered within the six-second rating window; trials without a completed response were retained for physiological analyses when physiological data were available but treated as missing for the corresponding self-report outcome. Nonresponse was rare (4 ratings, 0.1%); the difference in observation counts across the self-report models instead reflect the rating design, as intensity and emotion-label ratings were obtained only for sounds rated as negative. For neutral sounds, participants indicated whether the sound elicited a personal memory as a control to equate rating duration across trials (not analyzed here). Participants in the misophonia group additionally indicated whether each aversive sound represented a personal trigger. These responses were used to generate individualized stimulus sets for subsequent neuroimaging and neurostimulation sessions, described elsewhere (CITATION BLINDED, 2024). Participants also reported baseline subjective units of distress (SUDS; 0 “not distressed at all” - 9 “extremely distressed”) prior to the task.

We refer to these participant ratings of sound type as “participant-classified”, as they were later used in models to compare researcher versus participant classifications of sound type (i.e., neutral, aversive, or misophonic).

### Psychophysiological Data

Heart rate (HR) and galvanic skin response (GSR) were recorded continuously during the sound task and the neurostimulation session. Heart rate was recorded as part of the parent protocol but was not analyzed here because the present analyses focused a priori on electrodermal and self-report indices. Electrodermal reactivity (EDA), indexed using GSR, was the overarching signal of interest. The continuously recorded skin conductance responses (SCRs) reflect event-related sympathetic activation; two indices, including a peak amplitude measure and SCR frequency, were analyzed. For each baseline period, post-task period, and sound presentation, the maximum GSR value was extracted as a measure of peak sympathetic arousal. Additionally, phasic electrodermal activity was quantified using skin conductance responses (SCRs), which reflect transient increases in skin conductance associated with sympathetic nervous system activation in misophonia (Kumar et al., 2017) and beyond. SCRs were identified in AcqKnowledge as discrete increases in the GSR signal during sound presentations, and SCR frequency (i.e., the number of responses within a given period) was used as the primary index of stimulus-evoked autonomic reactivity. EDA was recorded at 1000 Hz and low-pass filtered at 1 Hz (finite-impulse-response filter, Blackman window, number of coefficients optimized). SCRs were identified in AcqKnowledge as increases in the signal of at least 0.02µS, and SCR frequency was defined as the number of such responses during each 6-s sound presentation. The session baseline refers to the value during the 180-s pre-task resting period, and the sound-locked baseline to the interval immediately preceding each sound.

### Statistical Analysis

As a preliminary analytic step, internal consistency of the misophonia severity measure was evaluated using Cronbach’s alpha, and bivariate correlations among the severity total score, Misophonia Questionnaire (MQ) total score, and dummy-coded group membership (0 = clinical control, 1 = misophonia) were computed to characterize the correspondence among misophonia indicators in this sample. Because MQ scores were used to define group membership, the AMISOS-R was used as the continuous severity index in all primary analyses to avoid tautology.

Mixed-effects models were used throughout to account for the nested structure of trial-level observations within participants. All models included a random intercept for the participant. Hypotheses 1, 2, and 3 were tested in the full analytic sample (N = 56), while Hypothesis 4 analyses were restricted to the misophonia group only (n = 28). Frequentist estimation was used for count and continuous outcomes; Bayesian estimation via Markov chain Monte Carlo sampling was used for ordinal and multinomial outcomes, given the advantages of full posterior inference for bounded and categorical response distributions. Model convergence was evaluated using RR statistics and effective sample size for Bayesian models. For frequentist mixed-effects models, standard assumptions were evaluated including linearity, homoscedasticity, and normality of residuals; for Poisson GLMMs, dispersion was assessed and model family selection was verified against zero-inflated and negative binomial alternatives. Age and sex were included as covariates in all models and retained only when they contributed significantly; non-significant demographic covariates were dropped for parsimony. The continuous misophonia severity predictor (AMISOS-R) was grand-mean centered prior to modeling. Where applicable, sound-locked baseline and session baseline physiological values and trial number were included as covariates to account for pre-stimulus arousal state and within-session habituation; full covariate estimates are reported in Supplemental Tables S5–S9 and S12-S16. The focal predictors – sound type, grand-mean-centered severity, and their interactions – were identical across all models; covariates were matched to each outcome’s measurement domain, such that physiological baselines were included only in models of physiological outcomes and baseline distress (SUDS) only in models of self-reported outcomes, while trial numbers were included throughout.

For Hypothesis 3, agreement between participant-classified and researcher-classified sound classifications was examined using a cross-tabulation of participant versus researcher classifications across the three sound categories (neutral, aversive, misophonic) within the misophonia group. Cohen’s kappa was computed to quantify overall classification agreement, and researcher classifications and participant classifications were considered to be in high agreement if κ > 0.60.

Finally, for H4b valence analyses, we had to modify the tested association. Specifically, valence was excluded as an outcome for participant-classified sound type analyses because participant sound classification was derived directly from valence ratings (i.e., negatively rated sounds were classified as misophonic or aversive; neutrally rated sounds as neutral). Predicting valence from participant sound type would therefore be circular, as the predictor was constructed from the outcome. Valence was retained as an outcome for researcher-classified sound type analyses with the full sample, in which sound categories were assigned independently of participant classifications, and valence could vary freely.

#### Multiple-comparison correction

Primary hypothesis tests (H1–H3) were evaluated at their nominal inferential thresholds. For the secondary, within-misophonia analyses (H4), we applied the Benjamini–Hochberg false-discovery-rate (FDR) procedure (*q* < .05) across the family of frequentist focal tests. Focal tests included effects of sound type, misophonia severity, and their interactions; nuisance covariates were not included in the correction family. We report FDR-adjusted *p*-values alongside unadjusted *p*-values. Bayesian models were not included in the FDR procedure because inference was based on posterior estimates and 95% credible intervals rather than frequentist *p*-values. Full FDR-adjusted results for the focal H4 tests are reported in Table S17.

## Results

Primary results are described in text, while full details of each model are in Tables S5–S16 in *Supplemental Materials.* Table 1 provides an analytic roadmap and summary of the primary findings for each hypothesis.

**Table 1.** Analytic Roadmap and Summary of Primary Findings.

| **Hypothesis** | **Classification / sample** | **Outcome** | **Model and focal predictors** | **Outcome-specific covariates** | **Primary result** |
|---|---|---|---|---|---|
| H1 | Researcher-classified<br>N = 56 | SCR frequency | Poisson GLMM<br>Sound type, AMISOS-R severity, Sound Type × Severity | SCR sound-locked baseline; SCR session baseline; trial number | Aversive, Misophonic > Neutral<br>Miso x Severity = ↑ SCR freq<br>Severity, Aversive x Severity: n.s. |
| H1 | Researcher-classified<br>N = 56 | Maximum EDA level | Linear mixed-effects model<br>Sound type, AMISOS-R severity, Sound Type × Severity | EDA sound-locked baseline; EDA session baseline; trial number | Aversive, Misophonic > Neutral<br>Severity, interactions: n.s. |
| H2 | Researcher-classified<br>N = 55 | Emotional valence | Binomial mixed-effects logistic regression<br>Sound type, AMISOS-R severity, Sound Type × Severity | Baseline SUDS; trial number | Aversive, Misophonic > Neutral<br>Severity = ↑<br>Miso x Severity = ↑; Aversive x Severity = ↓ |
| H2 | Researcher-classified<br>N = 55 | Emotion label | Bayesian categorical mixed-effects model<br>Sound type, AMISOS-R severity, Sound Type × Severity | Baseline SUDS; trial number | Miso → ↑ disgust, ↓ fear/anxiety; Aversive → ↑ sadness<br>Sound Type x Severity = n.s. |
| H2 | Researcher-classified<br>N = 56 | Emotional intensity | Bayesian cumulative-logit mixed-effects model<br>Sound type, AMISOS-R severity, Sound Type × Severity | Baseline SUDS; age; trial number | -<br>Aversive, Misophonic > Neutral<br>Miso x Severity = ↑; Aversive × Severity = ↓ |
| H3 | Misophonia group<br>n = 28 | Researcher-participant classification agreement | Cohen's κ<br>Researcher vs. participant sound classification | — | Substantial agreement (κ = .67)<br>Majority match: Neutral 90%, Aversive 74%, Misophonic 70% |
| H4 | Participant-classified<br>n = 28 | SCR frequency | Poisson GLMM<br>Participant sound type, AMISOS-R severity, Sound Type × Severity | SCR sound-locked baseline; SCR session baseline; trial number | Misophonic > Neutral (raw p = .041)<br>Aversive, severity, interactions = n.s.<br>**\*Did not survive FDR adjustment.** |
| H4 | Participant-classified<br>n = 28 | Maximum EDA level | Linear mixed-effects model<br>Participant sound type, AMISOS-R severity, Sound Type × Severity | EDA sound-locked baseline; EDA session baseline; trial number | Aversive, Misophonic > Neutral (survived FDR adjustment)<br>Severity, interactions = n.s. |
| H4 | Participant-classified<br>n = 27 | Participant sound classification | Multinomial mixed-effects logistic regression<br>AMISOS-R severity predicting aversive vs. neutral and misophonic vs. neutral classifications | Baseline SUDS; trial number | Severity: n.s. (aversive & misophonic vs. neutral)<br>**\*Did not survive FDR adjustment.** |
| H4 | Participant-classified<br>n = 27 | Emotion label | Bayesian categorical mixed-effects model<br>Misophonic vs. aversive sound type, AMISOS-R severity, Sound Type × Severity | Baseline SUDS; trial number | Miso vs. Aversive: ↓ fear/anxiety, ↑ disgust, ↓ sadness<br>Severity = ↑ fear/anxiety; interactions: n.s.<br>**\*Did not survive FDR adjustment.** |
| H4 | Participant-classified<br>n = 27 | Emotional intensity | Bayesian cumulative-logit mixed-effects model<br>Misophonic vs. aversive sound type, AMISOS-R severity, Sound Type × Severity | Baseline SUDS; trial number | Misophonic > Aversive<br>Severity, interaction: n.s.<br>**\*Did not survive FDR adjustment.** |

*Note. All mixed-effects outcome models included a participant random intercept. AMISOS-R = Amsterdam Misophonia Scale-Revised; EDA = electrodermal activity; SCR = skin conductance response; SUDS = Subjective Units of Distress Scale; GLMM = generalized linear mixed-effects model; CrI = credible interval. For Bayesian models, an effect is described as credible when the 95% CrI excludes 0. Frequentist significance shown here reflects the submitted model output.*

### Preliminary Bivariate Correlations

Group was defined using cutoffs from MQ (see *Methods*). As individual differences in misophonia severity, as well as group differences between our group with misophonia compared to the clinical control group, were of primary interest in this paper, we present here bivariate correlations among our clinical indicator (MQ total score), group (dummy coded, 0 = clinical control group, 1 = misophonia group), and the AMISOS-R total score, an indicator of misophonia symptom severity. Results indicated that all three variables were highly positively correlated (*r*s = .82–.87; see Table S4 in *Supplemental Materials*).

### Hypothesis 2a: Does higher misophonia severity predict greater sympathetic arousal in response to misophonic sounds, relative to aversive and neutral sounds?

#### Skin Conductance Responses

A Poisson generalized linear mixed-effects model was fit^1^ to SCR frequency (*N* = 4,177 observations; 56 participants; random intercept variance = 0.69, *SD* = 0.83) indicating that the majority of variability was between-person. Both researcher-classified sound type main effects were significant relative to neutral sounds (Aversive: *b* = 0.328, *SE* = 0.086, *z* = 3.82, *p* < .001; Misophonic: *b* = 0.296, *SE* = 0.087, *z* = 3.41, *p* < .001), indicating higher SCR frequency to both aversive and misophonic sounds compared to neutral sounds overall. The main effect of misophonia severity was not significant (*p* = .351). However, a significant Sound Type × Severity interaction emerged for misophonic sounds (*b* = 0.029, *SE* = 0.009, *z* = 3.27, *p* = .001), indicating that greater misophonia severity was associated with steeper increases in SCR frequency specifically during misophonic sound trials (Figure 2). The analogous interaction for aversive sounds was not significant (*b* = 0.015, *SE* = 0.009, *z* = 1.68, *p* = .093). To decompose the interaction, estimated misophonia severity slopes were computed separately for each sound type. No estimated slope were themselves significant: misophonic sounds (*b* = 0.017, 95% *CI* [−0.007, 0.040]) and neutral sounds (*b* = −0.012, 95% *CI* [−0.039, 0.014]); but the difference between these slopes was significant (*z* = −3.27, *p* = .003). The slope for aversive sounds did not differ significantly from neutral (*z* = −1.68, *p* = .213) or misophonic sounds (*z* = −2.02, *p* = .107). Baseline covariates performed as expected: sound-locked baseline was negatively associated with SCR frequency and session baseline positively so, with trial number reflecting within-session habituation (see Table S5).

**Figure 2.**
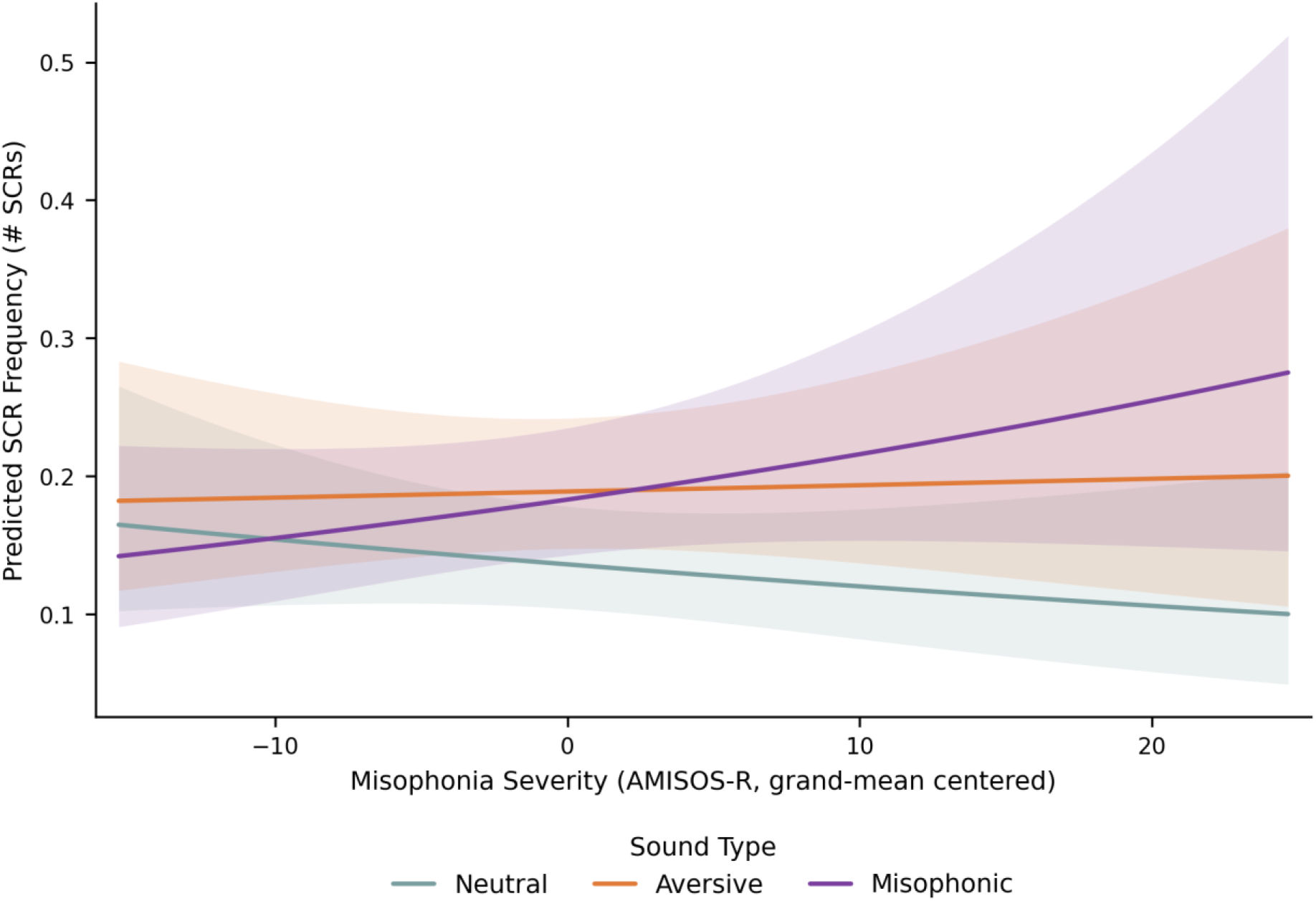
Misophonia Severity and Sound Type Interaction on SCR Frequency. Predicted SCR frequency from the generalized linear mixed-effects model is shown across grand-mean-centered misophonia severity (AMISOS-R) for researcher-classified neutral, aversive, and misophonic sounds. Shaded bands indicate 95% confidence intervals.

#### Maximum Galvanic Skin Response

A linear mixed-effects model was fit to maximum GSR amplitude (*N* = 4,177 observations; 56 participants; random intercept variance = 0.019, *SD* = 0.137), indicating that the majority of variability was within-person. Both sound type main effects were significant relative to neutral sounds (Aversive: *b* = 0.027, SE = 0.008, t(4111) = 3.27, *p* = .001; Misophonic: *b* = 0.022, SE = 0.008, t(4111) = 2.68, *p* = .007), indicating higher GSR amplitude to both aversive and misophonic sounds overall. The main effect of severity was not significant (*b* = −0.002, SE = 0.002, t(54.28) = −0.84, *p* = .398), nor did either Sound Type × Severity interaction reach significance (Aversive: *b* = −0.001, *p* = .151; Misophonic: *b* = 0.001, *p* = .344). Both baseline covariates were significant positive predictors, with sound-locked baseline indicating strong pre-to-sound carryover; trial number was not significantly associated with GSR amplitude (see Table S6).

### H2b: Does higher misophonia severity predict stronger negative emotional responses to misophonic sounds, relative to aversive and neutral sounds?

#### Valence

A binomial mixed-effects logistic regression was fit to valence ratings (neutral vs. negative; N = 4,099 observations; 55 participants; random intercept variance = 0.58, SD = 0.76), indicating moderate between-participant variability in baseline log-odds of negative valence endorsement. Both sound types were associated with substantially higher log-odds of negative valence relative to neutral sounds (Aversive: *b* = 2.19, SE = 0.10, z = 21.20, *p* < .001, OR = 8.91; Misophonic: *b* = 2.40, SE = 0.11, z = 22.15, *p* < .001, OR = 11.00). Severity showed a small positive main effect on negative valence across sound types (*b* = 0.03, SE = 0.01, z = 2.31, *p* = .021, OR = 1.03). A significant Sound Type × Severity interaction emerged for both sound types. For misophonic sounds, the severity slope was positive (*b* = 0.04, SE = 0.01, z = 3.72, *p* < .001, OR = 1.04), indicating greater likelihood of negative valence at higher severity specifically during misophonic trials. For aversive sounds, the slope was negative (*b* = −0.05, SE = 0.01, z = −5.04, *p* < .001, OR = 0.95), indicating that higher severity was paradoxically associated with reduced negative valence during aversive trials (see Figure S3). Baseline SUDS and trial number performed as expected (see Table S7).

#### Emotion Label

A Bayesian multinomial logit mixed-effects model was fit to negative emotion label endorsements (annoyed/angry [reference] vs. afraid/anxious, disgusted, sad; all R̂ = 1.00), with moderate between-participant variability in baseline category endorsement (afraid/anxious: SD = 0.72, 95% CrI [0.54, 0.94]; disgusted: SD = 0.70, 95% CrI [0.50, 0.93]; sad: SD = 0.94, 95% CrI [0.64, 1.31]).

Relative to neutral sounds, misophonic sounds were associated with credibly lower odds of endorsing afraid/anxious (*b* = −0.98, 95% CrI [−1.37, −0.59], OR = 0.38) and credibly higher odds of endorsing disgusted (*b* = 2.56, 95% CrI [1.98, 3.17], OR = 12.92) relative to annoyed/angry, indicating a strong shift toward disgust during misophonic trials; the sad contrast was uncertain (*b* = −1.05, 95% CrI [−2.30, 0.13]). Aversive sounds were associated with credibly higher odds of endorsing sad (*b* = 2.43, 95% CrI [1.60, 3.39], OR = 11.36) relative to annoyed/angry, while the afraid/anxious and disgusted contrasts were uncertain.

Contrary to hypothesis, severity was not credibly associated with any emotion category contrast (afraid/anxious: *b* = 0.01, 95% CrI [−0.03, 0.05]; disgusted: *b* = 0.02, 95% CrI [−0.05, 0.09]; sad: *b* = −0.04, 95% CrI [−0.14, 0.06]), and all Sound Type × Severity interactions were uncertain with credible intervals spanning zero (misophonic × afraid/anxious: *b* = −0.03, 95% CrI [−0.08, 0.01]; disgusted: *b* = −0.04, 95% CrI [−0.11, 0.03]; sad: *b* = −0.10, 95% CrI [−0.24, 0.03]). Baseline distress and trial number performed as expected (see Table S8).

#### Emotional Intensity

A Bayesian cumulative logit mixed-effects model was fit to emotion intensity ratings (all R̂ ≤ 1.01; Bulk ESS ≥ 616, indicating stable posterior estimation), with moderate between-participant variability in baseline intensity (SD = 0.85, 95% CrI [0.68, 1.05]).

Both sound type main effects were large and credible relative to neutral sounds (Aversive: *b* = 2.22, 95% CrI [2.01, 2.43], OR = 8.67; Misophonic: *b* = 2.54, 95% CrI [2.32, 2.76], OR = 12.06). Severity showed a small positive main effect on intensity across sound types (*b* = 0.03, 95% CrI [0.00, 0.06], OR = 1.03). Age was a small positive predictor; session baseline SUDS did not credibly predict intensity; trial number reflected modest within-session habituation (see Table S9). A credible Sound Type × Severity interaction emerged for both sound types: the severity slope was positive for misophonic sounds (*b* = 0.06, 95% CrI [0.04, 0.08], OR = 1.06), indicating greater intensity at higher severity specifically during misophonic trials, while the slope for aversive sounds was negative (*b* = −0.05, 95% CrI [−0.076, −0.03], OR = 0.965), indicating that higher severity was paradoxically associated with lower intensity during aversive trials (see Figure S4).

### Hypothesis 3: Do participants with misophonia classify sound types similarly to standardized, laboratory-based classification?

Agreement between participant-classified and researcher-classified sound types was substantial (Cohen’s κ = 0.671, *z* = 8.95, *p* < .001). Participant-majority classifications matched researcher classifications for 74% of Aversive sounds, 70% of Misophonic sounds, and 90% of Neutral sounds (see Table S10 in *Supplemental Materials*). Disagreements were modest and largely involved reclassification toward neutral: researcher-classified aversive sounds were most often relabeled as neutral (26%), and misophonic sounds were relabeled about equally as neutral and aversive, whereas aversive sounds were essentially never labeled misophonic (Table S10). These findings indicate that participant-perceived sound categories largely corresponded to researcher classifications within the misophonia sample, supporting the use of standardized, researcher-classified sound type as a grouping variable. However, as data were already analyzed as part of a larger set using researcher classification and given that there was a high degree of agreement between researcher and participants in sound classification, we opted to model participant classifications in subsequent analyses.

### Hypothesis 4a: Within the misophonia group only, will sympathetic arousal be greater for sounds classified as misophonic compared to neutral and aversive sounds?

#### Skin Conductance Response Frequency

A Poisson GLMM was fit to SCR frequency within the misophonia group (N = 2,145 observations; 28 participants; random intercept variance = 0.567, SD = 0.753), indicating substantial between-subject variability in overall SCR propensity.

Misophonic sound type predicted greater SCR frequency relative to neutral sounds at the unadjusted threshold (*b* = 0.385, *z* = 2.05, *p* = .041), but this effect did not survive FDR correction (*p*FDR = .164). Sound-level agreement between researcher and participant classifications for each stimulus is reported in Table S11. Aversive sounds did not differ from neutral sounds (*b* = 0.22, *z* = 1.20, *p* = .229), nor did neutral and aversive sounds differ from one another (*p* = .123). Contrary to the hypothesis, severity neither predicted SCR frequency (*p* = .940) nor interacted with participant-classified sound type (*p*s = .588–.856). Sound-locked baseline was negatively associated and session baseline positively associated with SCR frequency; trial number reflected within-session habituation (see Table S12).

#### Maximum Galvanic Skin Response

A linear mixed-effects model was fit to peak GSR amplitude within the misophonia group (N = 2,145 observations; 28 participants; random-intercept variance = 0.005, SD = 0.071), with residual trial-level variance larger (0.014, SD = 0.117), indicating that the majority of variability was within-person.

At the unadjusted threshold, both misophonic and aversive sounds elicited higher EDA amplitude than neutral sounds (Aversive: *b* = 0.027, *t*(2116) = 2.48, *p* = .013; Misophonic: *b* = 0.036, *t*(2119) = 2.97, *p* = .003). Following FDR correction, only the misophonic-versus-neutral contrast remained significant (*p*FDR = .036); the aversive-versus-neutral contrast did not (*p*FDR = .078). Misophonic and aversive sounds did not differ from one another (*b* = 0.009, *t*(2114) = 0.74, *p* = .459). Severity neither predicted GSR amplitude (*p* = .837) nor interacted with sound type (*p*s = .260 - .437). Sound-locked baseline was the dominant predictor of trial-level amplitude and session baseline was also positively associated; trial number reflected within-session habituation (see Table S13).

### Hypothesis 4b: Within the misophonia group, were negative emotional responses stronger for sounds personally classified as misophonic compared to aversive sounds?

#### Severity on sound classification

Given that participant classification was derived from valence ratings (see *Methods*), we opted to examine whether misophonia severity predicted sound classification. We fit a multinomial mixed-effects logistic regression model with participant-classified sound type (neutral [reference], aversive, misophonic) as the outcome (*N* = 2,071 observations; 27 participants). Between-participant variability in baseline classification tendencies was moderate for misophonic classifications (variance = 0.458) and smaller for aversive classifications (variance = 0.199), with a positive covariance (0.154) indicating that participants with higher baseline rates of misophonic classification also tended toward higher aversive classification rates.

Severity did not significantly predict aversive (*p* = .062) or misophonic (*p* = .540) classification relative to neutral (see Figure S2). Baseline distress predicted increased likelihood of classifying sounds as both aversive (b = 0.132, z = 2.02, *p* = .044, OR = 1.14) and misophonic (b = 0.199, z = 2.20, *p* = .028, OR = 1.22) relative to neutral. Trial number was a significant negative predictor of misophonic classification (b = −0.014, z = −6.47, *p* < .001, OR = 0.99), consistent with habituation, but not aversive classification (*p* = .360) (see Table S14).

#### Emotion Label

A Bayesian multinomial logit mixed-effects model was fit to negative-trial emotion labels (annoyed/angry [reference], afraid/anxious, disgusted, sad) within the misophonia group, restricted to aversive and misophonic trials (N = 1,284 observations; 27 participants; all R̂ ≈ 1.00; between-participant variability in baseline endorsement SDs = 0.63–0.91 across outcome logits). Neutral trials were excluded by design.

Relative to aversive sounds, misophonic sounds were associated with substantially lower odds of endorsing afraid/anxious (*b* = −1.57, 95% CrI [−2.18, −0.96], OR = 0.21) and sad (*b* = −3.82, 95% CrI [−6.18, −1.92], OR = 0.02), and higher odds of endorsing disgusted (*b* = 1.13, 95% CrI [0.53, 1.75], OR = 3.11), relative to annoyed/angry, indicating that misophonic stimuli disproportionately elicited disgust and anger whereas aversive stimuli elicited a broader profile of fear and sadness.

Partially in line with hypothesis, severity showed a modest positive association with afraid/anxious relative to annoyed/angry (*b* = 0.08, 95% CrI [0.02, 0.14], OR = 1.08) but was not credibly associated with disgust or sadness, and no Sound Type × Severity interaction was credible (all CrIs spanning zero). Baseline distress was negatively associated with disgust (*b* = −0.27, 95% CrI [−0.49, −0.06], OR = 0.76) and sadness (*b* = −0.36, 95% CrI [−0.68, −0.08], OR = 0.70) relative to annoyed/angry; trial number showed a credible negative association with disgust specifically (*b* = −0.02, 95% CrI [−0.02, −0.01], OR = 0.98), consistent with mild attenuation of disgust endorsement across the session (see Table S15).

#### Emotional Intensity

A Bayesian cumulative logistic mixed-effects model was fit to intensity ratings restricted to aversive and misophonic trials within the misophonia group (N = 954 observations; 27 participants; between-subject SD = 0.91, 95% CrI [0.63, 1.28]).

Misophonic sounds were rated substantially more intensely negative than aversive sounds (*b* = 3.05, 95% CrI [2.46, 3.65], OR = 21.12). Severity was not a credible main effect predictor of intensity (*b* = 0.007, 95% CrI [−0.07, 0.08], OR = 1.01). The Misophonic × Severity interaction was small with a credible interval just including zero (*b* = 0.05, 95% CrI [−0.004, 0.10], OR = 1.05), providing suggestive but inconclusive evidence that higher severity was associated with greater intensity for misophonic relative to aversive sounds. Trial number was a small negative predictor consistent with mild habituation; baseline distress did not credibly predict intensity (see Table S16).

## Discussion

This study examined physiological and emotional responses to misophonic, aversive, and neutral sounds using both researcher and participant classifications, and whether these responses varied by misophonia severity. Self-reported emotional responses showed the clearest and most consistent pattern: misophonic sounds elicited stronger, more negative reactions, particularly among individuals with greater severity. Physiological responses were more modest and measure-specific. Agreement between participant and laboratory sound classifications was substantial, supporting the validity of standardized stimulus sets while underscoring the value of participant-perceived labels.

The most theoretically informative finding was the bidirectional relationship between misophonia severity and emotional responding across sound types. Higher severity predicted greater intensity and more negative valence during misophonic trials, while a reliable inverse pattern emerged for aversive sounds, such that higher severity was associated with reduced intensity and less negative valence. This pattern replicates the field’s understanding of misophonia, whereby specific auditory cues acquire heightened emotional significance through repeated aversive associations while other negative stimuli become comparatively less impactful (Cisler & Koster, 2010; LeDoux & Pine, 2016; Mathews & MacLeod, 2005). These findings are therefore aligned with the literature emphasizing stimulus-specific salience than with a model of broadly elevated autonomic or affective reactivity.

Physiological responses showed a narrower and more selective pattern. Both misophonic and aversive sounds elicited greater sympathetic arousal than neutral sounds across participants, indicating that these stimuli are broadly arousing. However, misophonia severity was associated with trigger-specific sensitization only for SCR frequency, with no analogous effect for maximum GSR amplitude. This dissociation likely reflects the measurement window rather than a true absence of amplitude sensitivity. In the amplitude model, the pre-sound (sound-locked) baseline was by far the dominant predictor (Table S6), so peak amplitude was largely carried over from the pre-stimulus state; with a six-second sound and six-second rating window, the slow-moving signals has little time to recover between trials, leaving it less able to isolate misophonia-specific reactivity. SCR frequency, a phasic index, is more sensitive to brief, event-related increases. The broader pattern is consistent with prior work showing mixed and often modest autonomic differences in misophonia (Edelstein et al., 2013; Kumar et al., 2017; Schroder et al., 2019) and supports an interpretation in which misophonic responding is primarily mediated by higher-order affective and cognitive appraisal processes, with only partial engagement of peripheral autonomic pathways (Barrett, 2017; Gross, 2015). Several studies have documented significant GSR amplitude differences between individuals with misophonia and controls in response to trigger sounds (Kumar et al., 2017; Grossini et al., 2022), suggesting that amplitude effects may be more detectable in group-comparison designs with larger physiological contrasts than in continuous severity analyses within a misophonic sample.

The emotional response profile associated with misophonic stimuli was highly specific as well. Misophonic sounds disproportionately elicited anger and disgust, whereas aversive sounds were more strongly associated with sadness and fear, replicating the affective signature described in prior misophonia research (Jager et al., 2020; Rouw & Erfanian, 2018; Schroder et al., 2013). Critically, misophonia severity did not alter the distribution of emotion categories, only their intensity and valence. This dissociation between emotional quality and magnitude suggests that misophonia may be defined by a characteristic affective profile, with severity determining the degree to which that profile is expressed. Emotional responses also showed modest within-session habituation, but severity-related amplification of responses to misophonic sounds persisted beyond these temporal effects. We interpret this pattern as reflecting a persistent affective signal not tightly coupled with peripheral physiological arousal, akin to an affective alarm that continues to signal distress even as autonomic activation attenuates. While the qualitative profile of misophonic responding appears stable, the threshold for perceiving a sound as personally triggering was itself dynamic: both baseline distress and within-session habituation predicted misophonic, but not aversive, sound classification. This suggests that perceiving a sound as personally triggering reflects a dynamic, state-sensitive process rather than a fixed property of the stimulus. This pattern is consistent with appraisal-based accounts of emotion, in which the same stimulus acquires different affective significance depending on the perceiver’s current internal state (Barrett, 2017; Gross, 2015), with misophonic appraisal appearing particularly sensitive to fluctuations in baseline arousal and distress.

While this study featured several strengths, there are a few key limitations that warrant consideration. First, the modest sample size constrains sensitivity to small effects; effects at or above the minimum detectable threshold of approximately b = 2.0 can be interpreted with greater confidence, while smaller effects and null interactions involving severity should be treated cautiously. Indeed, by employing the FDR correction to H4 analyses, only the contrast for maximum GSR amplitude among misophonic vs neutral sounds survived the adjustment. Thus, as stated elsewhere, we present these data as preliminary in the subgroup analysis in particular. Second, the sample lacked racial, ethnic, and gender identity diversity, with most participants identifying as white women, limiting generalizability given known cultural variation in emotion expression and sensory processing (De Leersnyder et al., 2013; Henrich et al., 2010). The laboratory paradigm, while strengthening internal validity, differs from naturalistic misophonia experiences in which triggers are typically unexpected and embedded in interpersonal contexts, and the absence of measures such as HRV limits conclusions about parasympathetic contributions to severity-related differences (Beauchaine & Thayer, 2015; Thayer et al., 2012). Ongoing research in these areas is well justified. Next, although the hypotheses and statistical tests were specified prior to conducting the present analyses, these secondary analyses were not prospectively preregistered. Thus, there is no time-stamped, externally verifiable record of the analysis plan. To increase transparency, we report all planned models in full (Supplemental Tables S5–S16) and apply false-discovery-rate correction to the secondary frequentist analyses (H4). Another core limitation is that data collection predated several psychometrically refined misophonia measures (e.g., the S-FIVE (Vitoratou et al., 2021); Duke Misophonia Questionnaire (Rosenthal et al., 2021); and Duke-Vanderbilt Misophonia Screening Questionnaire (Williams et al., 2022)), which future severity-focused work should prioritize over the AMISOS-R. Finally, trial counts were approximately balanced across categories (31 aversive, 28 misophonic, and 30 neutral); although trial number was modeled to capture habituation, category-specific habituation cannot be fully ruled out. Relatedly, the stimuli were not normalized for loudness, so we cannot rule out that acoustic intensity differences across sound categories contributed to the observed arousal responses; equating stimuli on loudness is an important direction for future work.

Overall, our findings suggest that studies targeting severity-related effects in misophonia should prioritize emotional outcomes, particularly intensity and valence, over physiological arousal indices alone. Future work integrating momentary distress, cognitive appraisal, and central nervous system measures will be critical for clarifying the mechanisms underlying misophonic responding. In conclusion, misophonia appears to be characterized by selective amplification of affective responses to specific auditory cues, with severity shaping the magnitude of a qualitatively stable emotional profile. Continued integration of standardized stimuli, contextual variables, and multimethod outcome assessment will advance understanding of why certain sounds acquire such powerful emotional significance and how these responses might be more effectively treated.

## Supporting information

SuppMaterials

## Data Availability

All data produced in the present study are available upon reasonable request to the authors.

## CRediT authorship contribution statement

Jessica Y. Choi: Conceptualization, Data curation, Visualization, Writing – original draft, Writing – review & editing, Project administration. Skye C. Napolitano: Formal analysis, Data curation, Writing – original draft, Writing – review & editing. Shaurya N. Dave: Writing – original draft. Andrada D. Neacsiu: Conceptualization, Methodology, Investigation, Funding acquisition, Resources, Supervision, Writing – review & editing.

## Data availability statement

The data supporting the findings of this study are available from the corresponding author upon reasonable request.

## Footnotes

1 A Poisson GLMM was selected over zero-inflated alternatives as a dispersion test on a fixed-effects Poisson model indicated underdispersion (dispersion = 0.77), which ruled out negative binomial as an alternative. Additionally, across all zero-inflated Poisson specifications, the zero-inflation intercept was inestimable, and the random intercept approximated .70, indicating substantial between-subject heterogeneity that would otherwise be accounted for by a zero-inflated component. Together, these results support that a plain Poisson GLMM with random intercept was the most appropriate and parsimonious specification for these data.

