## Supplementary material for "(I Hear) Every Breath you Take: Misophonic Distress as a Severity Spectrum": SuppMaterials

### Appendix A. Figures

**Figure S1.** CONSORT diagram of participant flow in the parent study (NCT04348591)

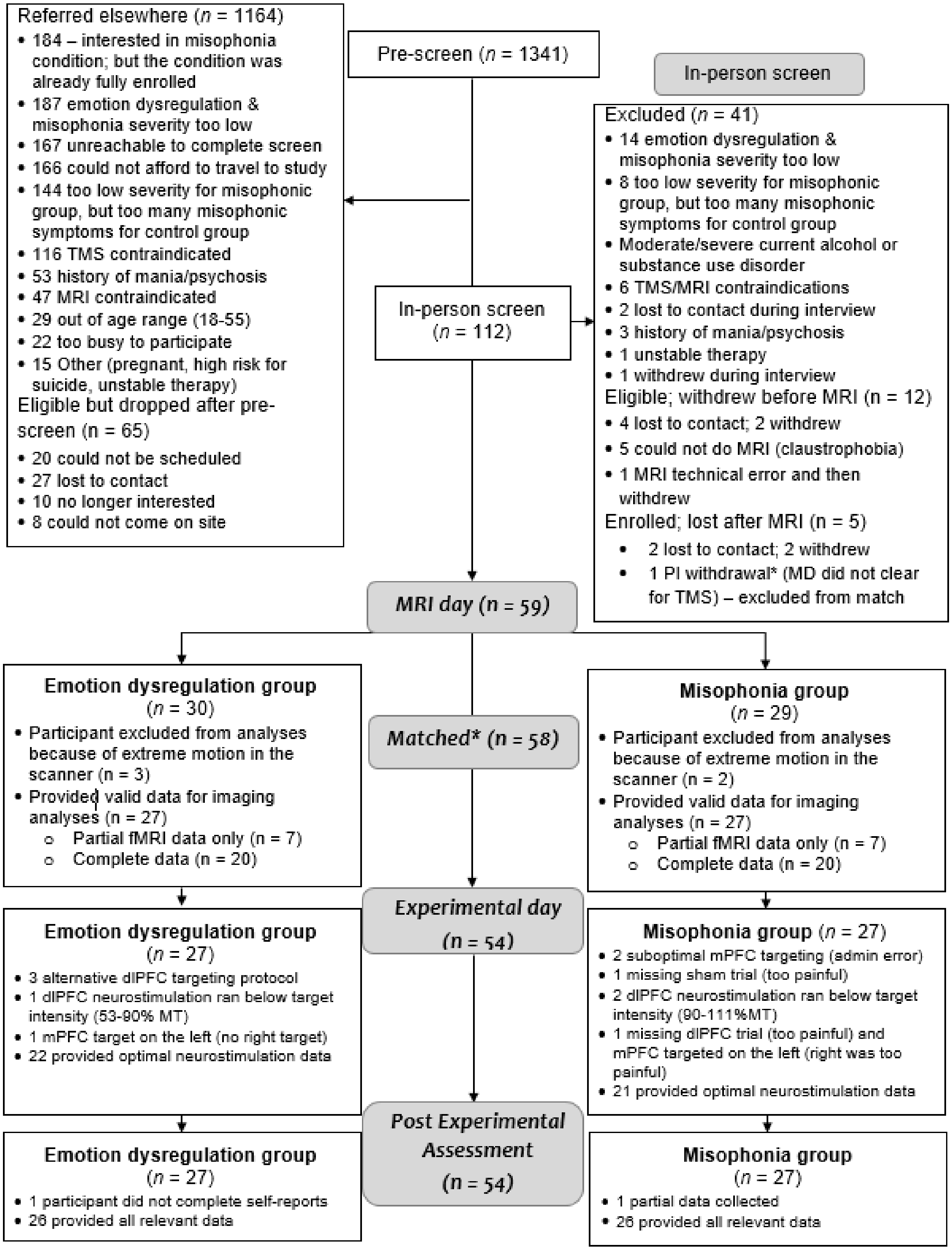

**Figure S2.** *Effect of Misophonia Severity and Researcher-Classified Sound Type on Probability of Participant Sound Classification*

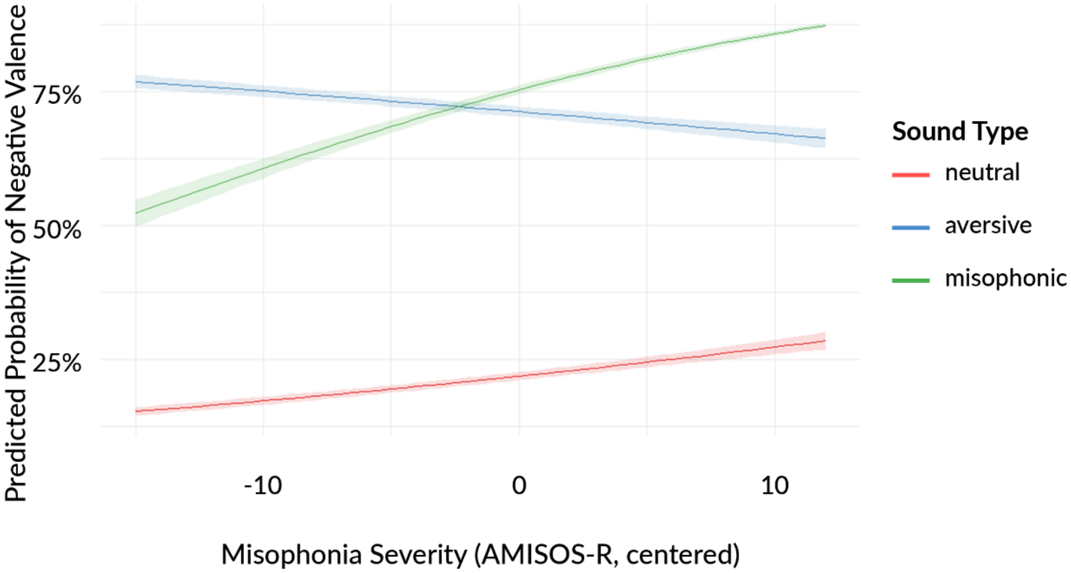


**Figure S3.** *Effect of Misophonia Severity and Researcher-Classified Sound Type on Probability of Negative Emotion Label*

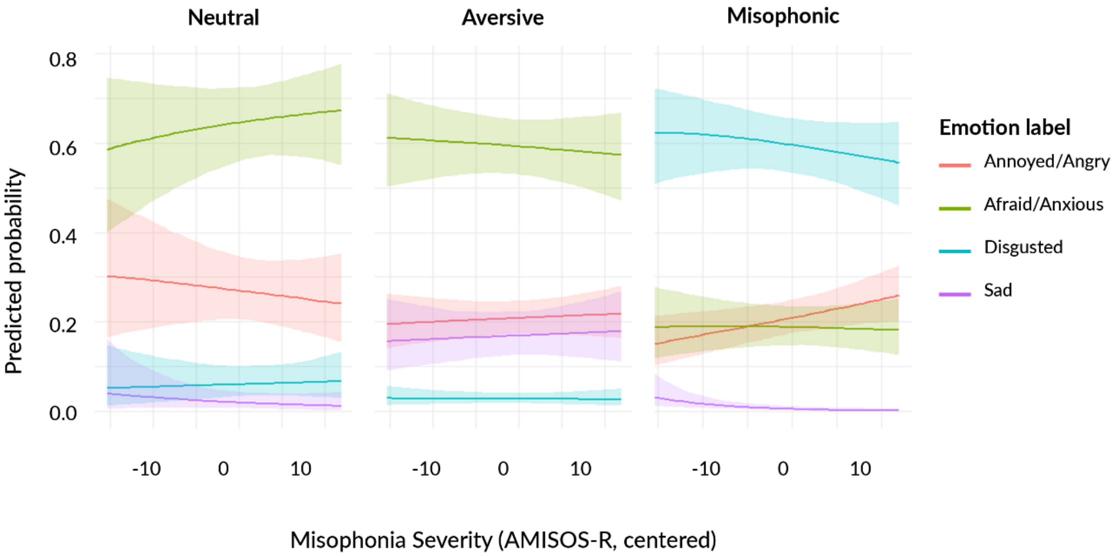

**Figure S4.** *Effect of Misophonia Severity and Researcher-Classified Sound Type on Probability of Sound Rating Intensity*

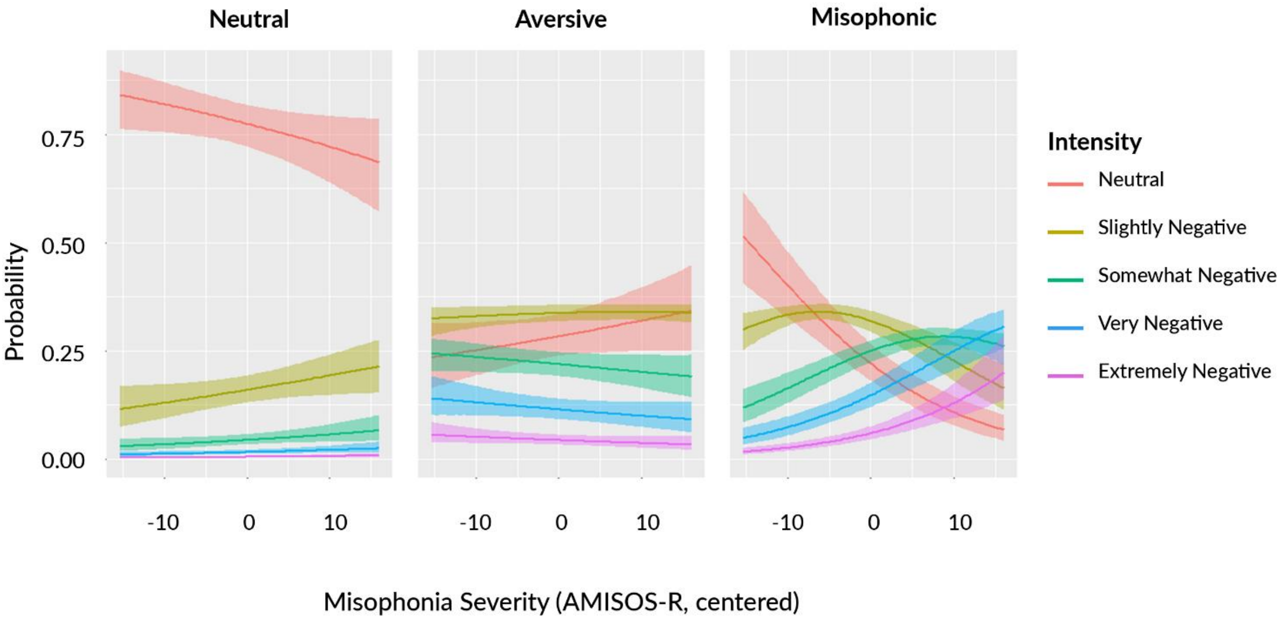

### Appendix B. Tables

**Table S1.** *Demographics by Group*

| Demographic Variables | Clinical control ($n$ = 28) | Misophonia ($n$ = 28) |
| --- | --- | --- |
| Mean age (SD) | 27.64 (8.27) | 29.11 (9.61) |
| Female sex at birth (n, %) | 26, 93% | 27, 96% |
| Women (n, %) | 24, 86% | 26, 93% |
| Genderqueer/Nonbinary (n, %) | 1, 4% | 1, 4% |
| Gender Nonconforming (n, %) | 1, 4% | 0 |
| Latinx Background (n, %) | 7, 25% | 1, 4% |
| Racial Background (n, %) | | |
| Asian/Asian American | 9, 32% | 1, 4% |
| Black/African American | 0 | 0 |
| Native American, American Indian, or Alaskan Native | 1, 4% | 0 |
| White/Caucasian | 16, 57% | 27, 96% |
| Middle Eastern | 2, 7% | 0 |
| Sexual Orientation (n, %) | | |
| Heterosexual | 19, 68% | 18, 64% |
| Gay/Lesbian | 1, 4% | 1, 4% |
| Bisexual | 5, 18% | 6, 21% |
| Queer/Pansexual/Demisexual | 1, 4% | 2, 7% |
| Questioning | 2, 7% | 1, 4% |
| Relationship Status (n, %) | | |
| Single, never married | 21, 75% | 16, 57% |
| Married | 4, 14% | 7, 25% |
| Divorced | 0 | 2, 7% |
| Living with Partner | 3, 11% | 3, 11% |
| Highest Educational Attainment (n, %) | | |
| High School Graduate | 4, 14% | 1, 4% |
| Some College | 5, 18% | 13, 46% |
| College Graduate | 12, 43% | 7, 25% |
| Some Graduate School | 3, 11% | 0 |
| Master’s Degree | 3, 11% | 6, 21% |
| Doctoral Degree | 1, 4% | 1, 4% |
| Annual Income (n, %) | | |

| | | |
|---|---|---|
| 0-$10,000 | 12, 43% | 8, 29% |
| $10,001 - $20,000 | 4, 14% | 1, 4% |
| $20,001 - $40,000 | 4, 14% | 4, 14% |
| $40,001 - $65,000 | 3, 11% | 5, 18% |
| $65,001 - $100,000 | 3, 11% | 4, 14% |
| > $100,000 | 2, 7% | 6, 21% |

*Note.* All percents rounded to the nearest whole integer.

**Table S2.** *Current DSM-5 Diagnoses by Group (SCID-5), Analytic Sample (N = 56)*

| Diagnosis | Clinical control (n = 28) | Misophonia (n = 28) |
|---|---|---|
| ***Depressive disorders*** | | |
| Major depressive disorder | 5 (17.9%) | 3 (10.7%) |
| Persistent depressive disorder | 5 (17.9%) | 2 (7.1%) |
| Premenstrual dysphoric disorder | 2 (7.1%) | 2 (7.1%) |
| ***Anxiety disorders*** | | |
| Social anxiety disorder | 14 (50.0%) | 9 (32.1%) |
| Generalized anxiety disorder | 12 (42.9%) | 6 (21.4%) |
| Specific phobia | 6 (21.4%) | 6 (21.4%) |
| Panic disorder | 1 (3.6%) | 1 (3.6%) |
| Other specified anxiety disorder | 2 (7.1%) | 4 (14.3%) |
| ***Obsessive-compulsive and related disorders*** | | |
| Obsessive-compulsive disorder | 0 (0.0%) | 1 (3.6%) |
| Body dysmorphic disorder | 3 (10.7%) | 1 (3.6%) |
| Hoarding disorder | 0 (0.0%) | 1 (3.6%) |
| Other specified OC-related disorder | 2 (7.1%) | 0 (0.0%) |
| ***Trauma- and stressor-related disorders*** | | |
| Posttraumatic stress disorder | 2 (7.1%) | 1 (3.6%) |
| Adjustment disorder | 0 (0.0%) | 1 (3.6%) |
| Other specified trauma-/stressor-related disorder | 1 (3.6%) | 1 (3.6%) |
| ***Feeding and eating disorders*** | | |
| Bulimia nervosa | 0 (0.0%) | 1 (3.6%) |
| Avoidant/restrictive food intake disorder | 0 (0.0%) | 1 (3.6%) |
| ***Neurodevelopmental and impulse-control disorders*** | | |
| Attention-deficit/hyperactivity disorder | 1 (3.6%) | 1 (3.6%) |
| Intermittent explosive disorder | 1 (3.6%) | 0 (0.0%) |
| **Mean no. of current diagnoses (SD)** | 2.04 (1.40) | 1.50 (1.86) |

*Note.* Values are n (%) of participants meeting current DSM-5 criteria on the Structured Clinical Interview for DSM-5 (SCID-5). Diagnoses for which no participant in either group met current criteria are omitted. The clinical-control group was characterized by elevated emotion dysregulation and required a DSM-5 diagnosis for eligibility; both groups excluded active substance use disorders, psychotic disorders, and Bipolar I disorder. Participants could meet criteria for more than one diagnosis.

**Table S3.** *Sound Stimuli by Researcher-Assigned Category*

| Aversive (n = 31) | Misophonic (n = 28) | Neutral (n = 30) |
| --- | --- | --- |
| 105 | 104_dogpanting | 109 |
| 116 | 722_walking | 170 |
| 134 | AppleCrunching | 171 |
| 260 | BelchSound | 172 |
| 261 | BreathingSounds | 206 |
| 276 | CoughingAndSniffing | 226 |
| 279 | CrispsAndPacket | 361 |
| 293 | CutlerySounds | 377 |
| 296 | Eating | 602 |
| 420 | EatingFood | 698 |
| 422 | EatingSaladCutlery | 704 |
| 502 | GulpingWater | 705 |
| 624 | iads_Chewing_724 | 725 |
| 700 | IADS_FemaleCough_242 | 726 |
| 703 | iads_Hiccup_245 | 728 |
| 709 | IADS_MaleCough_241 | 808 |
| 711 | iads_MaleSneeze_250 | 809 |
| 712 | IADS_MaleSnore_252 | 810 |
| 713 | iads_ManWheeze_244 | 811 |
| 714 | iads_NoseBlow_251 | 826 |
| AlarmClock | IADS_Panting_104 | BusyCafe |
| BabyCrying | IADS_Vomit_255 | FanSound |
| Buzzer | iads_Whistling_270 | FaucetSound |
| DentistDrill | IADS_Yawn_262 | HairDryerSound |
| FemaleCrying | Slurping | HelicopterSound |
| FemaleScream | SlurpingEating | KettleBoiling |
| JackHammer | Sniffing | RainSound |

| **Aversive (n = 31)** | **Misophonic (n = 28)** | **Neutral (n = 30)** |
| --- | --- | --- |
| MaleCrying | SoftChewing | ShowerSound |
| MultipleBabiesCrying | | VacuumCleaner |
| MultipleDogsBarking | | WashingMachine |
| ToddlerCrying | | |

*Note.* Categories reflect the researcher-assigned (a priori) classification used in analyses (31 aversive, 28 misophonic, 30 neutral; 89 total). Entries are stimulus file identifiers; numeric labels denote standardized database stimulus numbers.

**Table S4.** *Bivariate Correlations among Self-Reported Misophonia Symptom Measures and Group Status*

| | Group | AMISOS-R Total | MQ Total |
| --- | --- | --- | --- |
| Group | -- | .868*** | .818*** |
| AMISOS-R Total | .868*** | -- | .852*** |
| MQ Total | .818*** | .852*** | -- |

*Note*. ***$p < .001$.

**Table S5.** *Poisson GLMM: SCR Frequency, Researcher-Classified Sounds (H2a)*

| Parameter | b | SE | 95% CI | z | p |
|---|---|---|---|---|---|
| Sound Type: Aversive | 0.33 | 0.09 | [0.16, 0.50] | 3.82 | <.001 |
| Sound Type: Misophonic | 0.30 | 0.09 | [0.13, 0.47] | 3.41 | .001 |
| AMISOS-R (severity) | −0.01 | 0.01 | [−0.04, 0.01] | −0.93 | .351 |
| SCR Sound-Locked Baseline | −0.24 | 0.07 | [−0.36, −0.11] | −3.59 | <.001 |
| SCR Session Baseline | 0.14 | 0.03 | [0.07, 0.20] | 4.35 | <.001 |
| Trial Number | −0.01 | 0.00 | [−0.01, −0.00] | −5.92 | <.001 |
| Aversive × Severity | 0.01 | 0.01 | [−0.00, 0.03] | 1.68 | .093 |
| Misophonic × Severity | 0.03 | 0.01 | [0.01, 0.05] | 3.27 | .001 |
| **Random Effects** | | | | | |
| $\sigma^2$ | 1.52 | | | | |
| $\tau_{00}$ (Subject Intercept) | 0.69 | | | | |
| ICC | 0.31 | | | | |
| N (subjects) | 56 | | | | |
| Observations | 4,177 | | | | |
| Marginal $R^2$ / Conditional $R^2$ | 0.126 / 0.398 | | | | |
| AIC | 4594.13 | | | | |

*Note.* Reference category for sound type = Neutral sounds. b = log-mean (Poisson). SE = standard error. CI = 95% confidence interval. N = 56 subjects; 4,177 observations. Models also adjusted for age and sex; coefficients omitted.

**Table S6.** *Linear Mixed-Effects Model: Maximum GSR Amplitude, Researcher-Classified Sounds (H2a)*

| Parameter | b | SE | 95% CI | t | p |
|---|---|---|---|---|---|
| Sound Type: Aversive | 0.027 | 0.008 | [0.01, 0.04] | 3.27 | .001 |
| Sound Type: Misophonic | 0.022 | 0.008 | [0.01, 0.04] | 2.68 | .007 |
| AMISOS-R (severity) | −0.002 | 0.002 | [−0.01, 0.00] | −0.84 | .398 |
| GSR Sound-Locked Baseline | 0.904 | 0.006 | [0.89, 0.91] | 159.48 | <.001 |
| GSR Session Baseline | 0.100 | 0.010 | [0.08, 0.12] | 10.36 | <.001 |
| Trial Number | 0.000 | 0.000 | [−0.00, 0.00] | −1.78 | .075 |
| Aversive × Severity | −0.001 | 0.001 | [−0.00, 0.00] | −1.44 | .151 |
| Misophonic × Severity | 0.001 | 0.001 | [−0.00, 0.00] | 0.95 | .344 |
| **Random Effects** | | | | | |
| $\sigma^2$ | 0.04 | | | | |
| $\tau_{00}$ (Subject Intercept) | 0.02 | | | | |
| ICC | 0.31 | | | | |
| N (subjects) | 56 | | | | |
| Observations | 4,177 | | | | |
| Marginal $R^2$ / Conditional $R^2$ | 0.994 / 0.996 | | | | |
| AIC | −1174.29 | | | | |

*Note.* Reference category for sound type = Neutral sounds. b = unstandardized coefficient. SE = standard error. CI = 95% confidence interval. N = 56 subjects; 4,177 observations. Models also adjusted for age and sex; coefficients omitted.

**Table S7.** *Binomial Mixed-Effects Logistic Regression: Emotional Valence, Researcher-Classified Sounds (H2b)*

| Parameter | b | SE | 95% CI | z | p |
|---|---|---|---|---|---|
| Sound Type: Aversive | 2.19 | 0.10 | [1.98, 2.39] | 21.20 | <.001 |
| Sound Type: Misophonic | 2.40 | 0.11 | [2.18, 2.61] | 22.15 | <.001 |
| AMISOS-R (severity) | 0.03 | 0.01 | [0.00, 0.05] | 2.31 | .021 |
| Baseline SUDS | 0.13 | 0.08 | [−0.03, 0.28] | 1.56 | .119 |
| Trial Number | −0.004 | 0.001 | [−0.01, −0.00] | −2.54 | .011 |
| Aversive × Severity | −0.05 | 0.01 | [−0.07, −0.03] | −5.04 | <.001 |
| Misophonic × Severity | 0.04 | 0.01 | [0.02, 0.06] | 3.72 | <.001 |
| **Random Effects** | | | | | |
| $\sigma^2$ | 3.29 | | | | |
| $\tau_{00}$ (Subject Intercept) | 0.58 | | | | |
| ICC | 0.15 | | | | |
| N (subjects) | 55 | | | | |
| Observations | 4099 | | | | |
| Marginal $R^2$ / Conditional $R^2$ | 0.242 / 0.356 | | | | |
| AIC | 4430.37 | | | | |

*Note.* Reference category for sound type = Neutral sounds. b = log-odds. SE = standard error. CI = 95% confidence interval. N = 55 subjects; 4,099 observations. Models also adjusted for age and sex; coefficients omitted.

**Table S8.** *Bayesian Categorical Mixed-Effects Model: Emotion Label, Researcher-Classified Sounds (H2b)*

| **Panel A: Afraid/Anxious vs. Annoyed/Angry** | | | | | | |
|---|---|---|---|---|---|---|
| **Parameter** | **b** | **SE** | **95% CrI** | **OR** | **Rhat** | **ESS** |
| Sound Type: Aversive | 0.17 | 0.19 | [−0.21, 0.53] | 1.18 | 1.001 | 3006 |
| Sound Type: Misophonic | −0.98 | 0.20 | [−1.37, −0.59] | 0.38 | 1.003 | 2761 |
| AMISOS-R (severity) | 0.01 | 0.02 | [−0.03, 0.05] | 1.01 | 1.003 | 1993 |
| Baseline SUDS | −0.12 | 0.08 | [−0.28, 0.03] | 0.88 | 1.001 | 1944 |
| Trial Number | −0.008 | 0.002 | [−0.012, −0.003] | 0.99 | 0.999 | 5949 |
| Aversive × Severity | −0.02 | 0.02 | [−0.06, 0.02] | 0.98 | 1.001 | 2202 |
| Misophonic × Severity | −0.03 | 0.02 | [−0.08, 0.01] | 0.97 | 1.001 | 2310 |
| **Panel B: Disgusted vs. Annoyed/Angry** | | | | | | |
| **Parameter** | **b** | **SE** | **95% CrI** | **OR** | **Rhat** | **ESS** |
| Sound Type: Aversive | −0.51 | 0.34 | [−1.18, 0.18] | 0.60 | 1.002 | 2707 |
| Sound Type: Misophonic | 2.56 | 0.31 | [1.98, 3.17] | 12.92 | 1.002 | 2609 |
| AMISOS-R (severity) | 0.02 | 0.04 | [−0.05, 0.09] | 1.02 | 1.000 | 2108 |
| Baseline SUDS | −0.27 | 0.08 | [−0.44, −0.11] | 0.76 | 1.000 | 2319 |
| Trial Number | −0.015 | 0.003 | [−0.020, −0.009] | 0.99 | 1.000 | 6222 |
| Aversive × Severity | −0.02 | 0.04 | [−0.10, 0.05] | 0.98 | 1.001 | 2269 |
| Misophonic × Severity | −0.04 | 0.03 | [−0.11, 0.03] | 0.96 | 1.000 | 2112 |
| **Panel C: Sad vs. Annoyed/Angry** | | | | | | |
| **Parameter** | **b** | **SE** | **95% CrI** | **OR** | **Rhat** | **ESS** |
| Sound Type: Aversive | 2.43 | 0.45 | [1.60, 3.39] | 11.36 | 1.000 | 3493 |
| Sound Type: Misophonic | −1.05 | 0.61 | [−2.30, 0.13] | 0.35 | 1.001 | 2938 |
| AMISOS-R (severity) | −0.04 | 0.05 | [−0.14, 0.06] | 0.96 | 1.000 | 1895 |
| Baseline SUDS | −0.18 | 0.12 | [−0.40, 0.05] | 0.84 | 1.001 | 2217 |
| Trial Number | −0.014 | 0.003 | [−0.020, −0.007] | 0.99 | 1.000 | 6875 |
| Aversive × Severity | 0.04 | 0.05 | [−0.06, 0.14] | 1.04 | 1.001 | 1971 |
| Misophonic × Severity | −0.10 | 0.07 | [−0.24, 0.03] | 0.90 | 1.000 | 2141 |
| **Random Effects** | | | | | | |
| | **Afraid/Anxious** | **Disgusted** | **Sad** | | | |

| | | | |
|---|---|---|---|
| SD (Subject Intercept) | 0.72 [0.54, 0.94] | 0.70 [0.50, 0.93] | 0.94 [0.64, 1.31] |
| N (subjects) | 55 | 55 | 55 |
| Observations | 2,408 | 2,408 | 2,408 |

*Note.* Reference category for sound type = Neutral sounds. Reference category for emotion label = Annoyed/Angry. b = posterior mean log-odds. SE = posterior SD. CrI = credible interval (equal-tailed). OR = odds ratio. All Rhat ≤ 1.003 and ESS > 1,800 indicate adequate convergence and sampling efficiency. Models also adjusted for age and sex; coefficients omitted.

**Table S9.** *Bayesian Cumulative Logit Mixed-Effects Model: Emotional Intensity, Researcher-Classified Sounds (H2b)*

| Parameter | b | SE | 95% CrI | OR | Rhat | ESS |
|---|---|---|---|---|---|---|
| Sound Type: Aversive | 2.22 | 0.11 | [2.01, 2.43] | 8.67 | 1.001 | 2158 |
| Sound Type: Misophonic | 2.54 | 0.11 | [2.32, 2.76] | 12.06 | 1.001 | 2155 |
| AMISOS-R (severity) | 0.03 | 0.01 | [0.00, 0.06] | 1.03 | 1.003 | 866 |
| Baseline SUDS | 0.09 | 0.09 | [−0.08, 0.26] | 1.10 | 1.001 | 616 |
| Age | 0.03 | 0.01 | [0.00, 0.06] | 1.03 | 1.005 | 637 |
| Trial Number | −0.005 | 0.001 | [−0.008, −0.002] | 0.995 | 1.000 | 6178 |
| Aversive × Severity | −0.05 | 0.01 | [−0.07, −0.03] | 0.96 | 1.000 | 2053 |
| Misophonic × Severity | 0.06 | 0.01 | [0.04, 0.08] | 1.06 | 1.000 | 2081 |
| **Random Effects** | | | | | | |
| SD (Subject Intercept) | 0.85 [0.68, 1.05] | | | | | |
| N (subjects) | 56 | | | | | |
| Observations | 4,177 | | | | | |

*Note.* Reference category for sound type = Neutral sounds. b = posterior mean log-odds. SE = posterior SD. CrI = credible interval (equal-tailed). OR = odds ratio. All Rhat ≤ 1.01 and ESS > 400 indicate adequate convergence and sampling efficiency. Model also adjusted for sex; coefficient omitted.

**Table S10.** *Sound Classification Agreement by Participants and Researchers*

| | **Participant** | | |
| --- | --- | --- | --- |
| **Researcher** | *Neutral* | *Aversive* | *Misophonic* |
| *Neutral* | 89.66% | 6.90% | 3.45% |
| *Aversive* | 25.81% | 74.19% | 0% |
| *Misophonic* | 14.81% | 14.81% | 70.37% |

*Note.* Row percentages of sounds within each researcher-assigned category, with each sound assigned to its modal classification by misophonia-group participants.

**Table S11.** *Sound-Level Agreement Between Researcher and Participant Classifications (Misophonia Group)*

| Sound | Researcher | n | % Neu | % Avr | % Mis | Agreement | Majority |
| --- | --- | --- | --- | --- | --- | --- | --- |
| 700 | Aversive | 28 | 86 | 11 | 4 | 11% | No |
| 134 | Aversive | 19 | 68 | 16 | 16 | 16% | No |
| JackHammer | Aversive | 27 | 67 | 19 | 15 | 19% | No |
| 502 | Aversive | 27 | 78 | 22 | 0 | 22% | No |
| MultipleDogsBarking | Aversive | 24 | 42 | 29 | 29 | 29% | No |
| 703 | Aversive | 27 | 59 | 30 | 11 | 30% | No |
| AlarmClock | Aversive | 28 | 46 | 36 | 18 | 36% | No |
| DentistDrill | Aversive | 25 | 44 | 40 | 16 | 40% | No |
| 713 | Aversive | 26 | 38 | 42 | 19 | 42% | Yes |
| ToddlerCrying | Aversive | 28 | 36 | 43 | 21 | 43% | Yes |
| 709 | Aversive | 28 | 43 | 46 | 11 | 46% | Yes |
| 420 | Aversive | 27 | 30 | 48 | 22 | 48% | Yes |
| 624 | Aversive | 27 | 44 | 48 | 7 | 48% | Yes |
| BabyCrying | Aversive | 27 | 37 | 48 | 15 | 48% | Yes |
| 116 | Aversive | 28 | 32 | 50 | 18 | 50% | Yes |
| 714 | Aversive | 27 | 41 | 52 | 7 | 52% | Yes |
| Buzzer | Aversive | 27 | 33 | 52 | 15 | 52% | Yes |
| 711 | Aversive | 28 | 32 | 54 | 14 | 54% | Yes |
| 261 | Aversive | 28 | 29 | 57 | 14 | 57% | Yes |
| 422 | Aversive | 28 | 32 | 57 | 11 | 57% | Yes |

| **Sound** | **Researcher** | **n** | **% Neu** | **% Avr** | **% Mis** | **Agreement** | **Majority** |
|---|---|---|---|---|---|---|---|
| MultipleBabiesCrying | Aversive | 28 | 29 | 57 | 14 | 57% | Yes |
| MaleCrying | Aversive | 27 | 37 | 59 | 4 | 59% | Yes |
| 105 | Aversive | 28 | 32 | 61 | 7 | 61% | Yes |
| FemaleCrying | Aversive | 28 | 36 | 61 | 4 | 61% | Yes |
| 260 | Aversive | 28 | 21 | 64 | 14 | 64% | Yes |
| 293 | Aversive | 28 | 32 | 64 | 4 | 64% | Yes |
| 276 | Aversive | 28 | 18 | 68 | 14 | 68% | Yes |
| 296 | Aversive | 28 | 25 | 71 | 4 | 71% | Yes |
| 712 | Aversive | 28 | 14 | 75 | 11 | 75% | Yes |
| FemaleScream | Aversive | 28 | 18 | 82 | 0 | 82% | Yes |
| 279 | Aversive | 28 | 0 | 93 | 7 | 93% | Yes |
| iads_Hiccup_245 | Misophonic | 28 | 61 | 32 | 7 | 7% | No |
| 722_walking | Misophonic | 27 | 67 | 11 | 22 | 22% | No |
| iads_MaleSneeze_250 | Misophonic | 28 | 46 | 29 | 25 | 25% | No |
| IADS_Vomit_255 | Misophonic | 28 | 7 | 64 | 29 | 29% | No |
| IADS_Panting_104 | Misophonic | 27 | 22 | 44 | 33 | 33% | No |
| IADS_Yawn_262 | Misophonic | 27 | 48 | 19 | 33 | 33% | No |
| 104_dogpanting | Misophonic | 28 | 18 | 46 | 36 | 36% | No |
| BelchSound | Misophonic | 28 | 14 | 50 | 36 | 36% | No |
| iads_NoseBlow_251 | Misophonic | 27 | 26 | 37 | 37 | 37% | Yes |
| iads_ManWheeze_244 | Misophonic | 28 | 14 | 39 | 46 | 46% | Yes |
| IADS_FemaleCough_242 | Misophonic | 28 | 7 | 43 | 50 | 50% | Yes |
| BreathingSounds | Misophonic | 28 | 29 | 14 | 57 | 57% | Yes |
| iads_Whistling_270 | Misophonic | 25 | 12 | 28 | 60 | 60% | Yes |
| CoughingAndSniffing | Misophonic | 28 | 11 | 29 | 61 | 61% | Yes |
| IADS_MaleCough_241 | Misophonic | 28 | 14 | 25 | 61 | 61% | Yes |
| IADS_MaleSnore_252 | Misophonic | 28 | 4 | 36 | 61 | 61% | Yes |
| Sniffing | Misophonic | 28 | 14 | 18 | 68 | 68% | Yes |
| CutlerySounds | Misophonic | 27 | 7 | 22 | 70 | 70% | Yes |
| GulpingWater | Misophonic | 28 | 7 | 14 | 79 | 79% | Yes |
| AppleCrunching | Misophonic | 28 | 14 | 0 | 86 | 86% | Yes |
| CrispsAndPacket | Misophonic | 28 | 4 | 11 | 86 | 86% | Yes |

| Sound | Researcher | n | % Neu | % Avr | % Mis | Agreement | Majority |
|---|---|---|---|---|---|---|---|
| Eating | Misophonic | 28 | 0 | 7 | 93 | 93% | Yes |
| EatingFood | Misophonic | 28 | 0 | 7 | 93 | 93% | Yes |
| EatingSaladCutlery | Misophonic | 28 | 4 | 4 | 93 | 93% | Yes |
| Slurping | Misophonic | 28 | 0 | 7 | 93 | 93% | Yes |
| iads_Chewing_724 | Misophonic | 28 | 0 | 4 | 96 | 96% | Yes |
| SoftChewing | Misophonic | 28 | 0 | 4 | 96 | 96% | Yes |
| SlurpingEating | Misophonic | 27 | 0 | 0 | 100 | 100% | Yes |
| 728 | Neutral | 27 | 19 | 26 | 56 | 19% | No |
| 704 | Neutral | 27 | 33 | 48 | 19 | 33% | No |
| 171 | Neutral | 11 | 36 | 45 | 18 | 36% | No |
| 170 | Neutral | 16 | 44 | 31 | 25 | 44% | Yes |
| 109 | Neutral | 22 | 45 | 41 | 14 | 45% | Yes |
| RainSound | Neutral | 2 | 50 | 50 | 0 | 50% | Yes |
| 725 | Neutral | 18 | 56 | 17 | 28 | 56% | Yes |
| 726 | Neutral | 22 | 64 | 23 | 14 | 64% | Yes |
| 361 | Neutral | 23 | 65 | 22 | 13 | 65% | Yes |
| 808 | Neutral | 12 | 67 | 25 | 8 | 67% | Yes |
| 811 | Neutral | 3 | 67 | 0 | 33 | 67% | Yes |
| 206 | Neutral | 22 | 68 | 18 | 14 | 68% | Yes |
| 226 | Neutral | 17 | 71 | 24 | 6 | 71% | Yes |
| 172 | Neutral | 15 | 73 | 7 | 20 | 73% | Yes |
| 377 | Neutral | 15 | 73 | 20 | 7 | 73% | Yes |
| 826 | Neutral | 11 | 73 | 18 | 9 | 73% | Yes |
| BusyCafe | Neutral | 22 | 73 | 27 | 0 | 73% | Yes |
| HelicopterSound | Neutral | 27 | 81 | 15 | 4 | 81% | Yes |
| WashingMachine | Neutral | 27 | 81 | 15 | 4 | 81% | Yes |
| 809 | Neutral | 6 | 83 | 17 | 0 | 83% | Yes |
| FanSound | Neutral | 26 | 88 | 4 | 8 | 88% | Yes |
| 698 | Neutral | 11 | 91 | 0 | 9 | 91% | Yes |
| 705 | Neutral | 23 | 91 | 9 | 0 | 91% | Yes |
| HairDryerSound | Neutral | 25 | 92 | 8 | 0 | 92% | Yes |
| FaucetSound | Neutral | 20 | 95 | 5 | 0 | 95% | Yes |

| Sound | Researcher | n | % Neu | % Avr | % Mis | Agreement | Majority |
|---|---|---|---|---|---|---|---|
| KettleBoiling | Neutral | 26 | 96 | 4 | 0 | 96% | Yes |
| VacuumCleaner | Neutral | 24 | 96 | 4 | 0 | 96% | Yes |
| 602 | Neutral | 5 | 100 | 0 | 0 | 100% | Yes |
| 810 | Neutral | 5 | 100 | 0 | 0 | 100% | Yes |
| ShowerSound | Neutral | 19 | 100 | 0 | 0 | 100% | Yes |

*Note.* Researcher-assigned category versus how misophonia-group participants classified each sound (n = participant classifications). Agreement = % classifying the sound as its researcher category; Majority = No indicates the modal participant classification differed; sounds whose researcher category tied for the modal classification are counted as Yes. Overall sound-level agreement was substantial (Cohen’s $\kappa = .67$).

**Table S12.** *Poisson GLMM: SCR Frequency, Participant-Classified Sounds (H4a)*

| Parameter | b | SE | 95% CI | z | p |
| --- | --- | --- | --- | --- | --- |
| Sound Type: Aversive | 0.22 | 0.18 | [−0.14, 0.57] | 1.20 | .229 |
| Sound Type: Misophonic | 0.39 | 0.19 | [0.02, 0.75] | 2.05 | .041 |
| AMISOS-R (severity) | 0.00 | 0.03 | [−0.06, 0.06] | −0.07 | .940 |
| SCR Sound-Locked Baseline | −0.28 | 0.09 | [−0.45, −0.10] | −3.13 | .002 |
| SCR Session Baseline | 0.11 | 0.04 | [0.03, 0.19] | 2.74 | .006 |
| Trial Number | −0.01 | 0.00 | [−0.01, −0.01] | −5.51 | <.001 |
| Aversive × Severity | 0.01 | 0.02 | [−0.03, 0.05] | 0.54 | .588 |
| Misophonic × Severity | 0.00 | 0.02 | [−0.03, 0.04] | 0.22 | .826 |
| **Random Effects** | | | | | |
| $\sigma^2$ | 1.51 | | | | |
| $\tau_{00}$ (Subject Intercept) | 0.57 | | | | |
| ICC | 0.27 | | | | |
| N (subjects) | 28 | | | | |
| Observations | 2,145 | | | | |
| Marginal $R^2$ / Conditional $R^2$ | 0.125 / 0.364 | | | | |
| AIC | 2445.28 | | | | |

*Note.* Reference category for sound type = Neutral sounds. Analyses restricted to misophonia group (n = 28). b = log-mean (Poisson). SE = standard error. CI = 95% confidence interval. N = 28 subjects; 2,145 observations. Models also adjusted for age and sex; coefficients omitted.

**Table S13.** *Linear Mixed-Effects Model: Maximum GSR Amplitude, Participant-Classified Sounds (H4a)*

| Parameter | b | SE | 95% CI | t | p |
|---|---|---|---|---|---|
| Sound Type: Aversive | 0.03 | 0.011 | [0.01, 0.05] | 2.48 | .013 |
| Sound Type: Misophonic | 0.04 | 0.012 | [0.01, 0.06] | 2.97 | .003 |
| AMISOS-R (severity) | −0.001 | 0.003 | [−0.01, 0.00] | −0.21 | .837 |
| GSR Sound-Locked Baseline | 0.91 | 0.009 | [0.89, 0.93] | 99.08 | <.001 |
| GSR Session Baseline | 0.07 | 0.014 | [0.04, 0.10] | 5.00 | <.001 |
| Trial Number | −0.001 | 0.000 | [−0.00, −0.00] | −7.39 | <.001 |
| Aversive × Severity | −0.001 | 0.001 | [−0.00, 0.00] | −1.13 | .260 |
| Misophonic × Severity | −0.001 | 0.001 | [−0.00, 0.00] | −0.78 | .437 |
| **Random Effects** | | | | | |
| $\sigma^2$ | 0.01 | | | | |
| $\tau_{00}$ (Subject Intercept) | 0.01 | | | | |
| ICC | 0.27 | | | | |
| N (subjects) | 28 | | | | |
| Observations | 2,145 | | | | |
| Marginal $R^2$ / Conditional $R^2$ | 0.989 / 0.992 | | | | |
| AIC | −2903.80 | | | | |

*Note.* Reference category for sound type = Neutral sounds. Analyses restricted to misophonia group (n = 28). b = unstandardized coefficient. SE = standard error. CI = 95% confidence interval. N = 28 subjects; 2,145 observations. Models also adjusted for age and sex; coefficients omitted.

**Table S14.** *Multinomial Mixed-Effects Logistic Regression: Participant Sound Classification (H4b)*

| Parameter | b | SE | 95% CI | z | p |
|---|---|---|---|---|---|
| **Aversive vs. Neutral** | | | | | |
| AMISOS-R (severity) | −0.032 | 0.017 | [−0.066, 0.002] | −1.86 | .062 |
| Baseline SUDS | 0.132 | 0.065 | [0.004, 0.260] | 2.02 | .044 |
| Trial Number | −0.002 | 0.002 | [−0.006, 0.002] | −0.92 | .360 |
| **Misophonic vs. Neutral** | | | | | |
| AMISOS-R (severity) | −0.015 | 0.024 | [−0.062, 0.032] | −0.61 | .540 |
| Baseline SUDS | 0.199 | 0.090 | [0.022, 0.376] | 2.20 | .028 |
| Trial Number | −0.014 | 0.002 | [−0.019, −0.010] | −6.47 | <.001 |
| **Random Effects** | | | | | |
| Variance (Aversive) | 0.199 | | | | |
| Variance (Misophonic) | 0.458 | | | | |
| Covariance | 0.154 | | | | |
| N (subjects) | 27 | | | | |
| Observations | 2,071 | | | | |
| AIC | 4356.76 | | | | |

*Note.* Reference category = Neutral sounds. Intercepts omitted. Analyses restricted to misophonia group ($n = 27$). b = log-odds. SE = standard error. CI = 95% confidence interval. Models also adjusted for age and sex; coefficients omitted.

**Table S15.** *Bayesian Categorical Mixed-Effects Model: Emotion Label, Participant-Classified Sounds (H4b)*

| **Panel A: Afraid/Anxious vs. Annoyed/Angry** | | | | | | |
| --- | --- | --- | --- | --- | --- | --- |
| **Parameter** | **b** | **SE** | **95% CrI** | **OR** | **Rhat** | **ESS** |
| Sound Type: Misophonic | −1.57 | 0.31 | [−2.18, −0.96] | 0.21 | 1.001 | 3053 |
| AMISOS-R (severity) | 0.08 | 0.03 | [0.02, 0.14] | 1.08 | 1.003 | 2277 |
| Baseline SUDS | −0.11 | 0.09 | [−0.30, 0.07] | 0.89 | 1.001 | 2122 |
| Trial Number | −0.004 | 0.003 | [−0.011, 0.001] | 1.00 | 0.999 | 6625 |
| Misophonic × Severity | −0.008 | 0.030 | [−0.066, 0.049] | 0.99 | 1.001 | 2868 |
| **Panel B: Disgusted vs. Annoyed/Angry** | | | | | | |
| **Parameter** | **b** | **SE** | **95% CrI** | **OR** | **Rhat** | **ESS** |
| Sound Type: Misophonic | 1.13 | 0.32 | [0.53, 1.75] | 3.11 | 1.000 | 3004 |
| AMISOS-R (severity) | 0.02 | 0.04 | [−0.05, 0.10] | 1.02 | 1.002 | 2386 |
| Baseline SUDS | −0.27 | 0.11 | [−0.49, −0.06] | 0.76 | 1.000 | 2255 |
| Trial Number | −0.016 | 0.003 | [−0.022, −0.010] | 0.98 | 1.000 | 6899 |
| Misophonic × Severity | −0.028 | 0.033 | [−0.092, 0.035] | 0.97 | 1.001 | 2620 |
| **Panel C: Sad vs. Annoyed/Angry** | | | | | | |
| **Parameter** | **b** | **SE** | **95% CrI** | **OR** | **Rhat** | **ESS** |
| Sound Type: Misophonic | −3.82 | 1.08 | [−6.18, −1.92] | 0.02 | 1.000 | 3657 |
| AMISOS-R (severity) | 0.06 | 0.04 | [−0.02, 0.15] | 1.06 | 1.001 | 2397 |
| Baseline SUDS | −0.36 | 0.15 | [−0.68, −0.08] | 0.70 | 1.001 | 2823 |
| Trial Number | −0.008 | 0.005 | [−0.017, 0.002] | 0.99 | 0.999 | 6998 |
| Misophonic × Severity | 0.006 | 0.092 | [−0.172, 0.189] | 1.01 | 1.000 | 3470 |
| **Random Effects** | | | | | | |
| | **Afraid/Anxious** | **Disgusted** | **Sad** | | | |
| SD (Subject Intercept) | 0.63 [0.39, 0.94] | 0.77 [0.51, 1.13] | 0.91 [0.48, 1.50] | | | |
| N (subjects) | 27 | 27 | 27 | | | |
| Observations | 1,284 | 1,284 | 1,284 | | | |

*Note.* Reference category for sound type = Aversive sounds. Reference category for emotion label = Annoyed/Angry. Analyses restricted to misophonia group. b = posterior mean log-odds. SE = posterior SD. CrI = credible interval (equal-tailed). OR = odds ratio. All Rhat ≤ 1.003 and ESS > 2,100 indicate adequate convergence and sampling efficiency. Models also adjusted for age and sex; coefficients omitted.

**Table S16.** *Bayesian Cumulative Logit Mixed-Effects Model: Emotional Intensity, Participant-Classified Sounds (H4b)*

| Parameter | b | SE | 95% CrI | OR | Rhat | ESS |
| --- | --- | --- | --- | --- | --- | --- |
| Sound Type: Misophonic | 3.05 | 0.30 | [2.46, 3.65] | 21.12 | 1.003 | 2658 |
| AMISOS-R (severity) | 0.007 | 0.04 | [−0.07, 0.08] | 1.01 | 1.004 | 1411 |
| Baseline SUDS | −0.11 | 0.12 | [−0.35, 0.14] | 0.90 | 1.000 | 1322 |
| Trial Number | −0.012 | 0.003 | [−0.018, −0.005] | 0.99 | 0.999 | 9237 |
| Misophonic × Severity | 0.05 | 0.03 | [−0.004, 0.10] | 1.05 | 1.003 | 2548 |
| **Random Effects** | | | | | | |
| SD (Subject Intercept) | 0.91 [0.63, 1.28] | | | | | |
| N (subjects) | 27 | | | | | |
| Observations | 954 | | | | | |

*Note.* Reference category for sound type = Aversive sounds. Analyses restricted to aversive and misophonic trials within the misophonia group. b = posterior mean log-odds. SE = posterior SD. CrI = credible interval (equal-tailed). OR = odds ratio. All Rhat ≤ 1.004 and ESS > 1,300 indicate adequate convergence and sampling efficiency. Models also adjusted for age and sex; coefficients omitted.

**Table S17.** *Benjamini–Hochberg FDR Correction for Secondary (H4) Frequentist Tests*

| Model / outcome — contrast | Raw p | BH-adjusted p | Survives q < .05? |
| --- | --- | --- | --- |
| Maximum GSR amplitude (LMM) — Sound: Misophonic vs Neutral | .003 | .036 | Yes |
| Maximum GSR amplitude (LMM) — Sound: Aversive vs Neutral | .013 | .078 | No |
| SCR frequency (Poisson GLMM) — Sound: Misophonic vs Neutral | .041 | .164 | No |
| Participant sound classification (multinomial) — Severity: Aversive vs Neutral | .062 | .186 | No |
| SCR frequency (Poisson GLMM) — Sound: Aversive vs Neutral | .229 | .520 | No |
| Maximum GSR amplitude (LMM) — Aversive × Severity | .260 | .520 | No |
| Maximum GSR amplitude (LMM) — Misophonic × Severity | .437 | .749 | No |
| Participant sound classification (multinomial) — Severity: Misophonic vs Neutral | .540 | .784 | No |
| SCR frequency (Poisson GLMM) — Aversive × Severity | .588 | .784 | No |
| SCR frequency (Poisson GLMM) — Misophonic × Severity | .826 | .913 | No |
| Maximum GSR amplitude (LMM) — AMISOS-R severity | .837 | .913 | No |
| SCR frequency (Poisson GLMM) — AMISOS-R severity | .940 | .940 | No |

*Note.* False-discovery-rate (Benjamini–Hochberg, $q < .05$) correction applied to the H4 within-misophonia focal frequentist tests; H1–H3 primary tests and Bayesian models were not included. Only the misophonic-versus-neutral maximum-GSR-amplitude contrast survived correction.
